# A Tutorial on Population State-Transition Models in R: Modeling Open Populations by Age and Calendar Year

**DOI:** 10.64898/2026.12.23.26371315

**Authors:** Jane Fan, Eline Krijkamp, Hawre Jalal, Petros Pechlivanoglou, Jeremy D. Goldhaber-Fiebert, Fernando Alarid-Escudero

## Abstract

Decision models allow for the simulation of the long-term consequences of alternative strategies under uncertainty to inform policy questions. Many of these policy questions in health and medicine concern an open population whose composition changes over time; for instance, projecting the prevalence of a disease in a country in a future year, evaluating the benefits of an intervention implemented in a population over an extended policy horizon, and making decisions about resource allocation at the population level, all of which require accounting for population aging and flows (e.g., births). In this tutorial, we discuss population state-transition models (pSTMs), a type of decision model that extends the widely-used cohort state-transition (Markov) model to incorporate evolving demographic processes in an open population, indexing by age and calendar year. We provide a coherent matrix formulation of pSTMs that uses a multidimensional transition probability array and accounts for demographic processes, competing risks, and a burn-in that generates an initial population health-state distribution consistent with the model’s dynamics. We also give rigorous definitions of epidemiological outcomes, including crude, age-specific, and age-adjusted prevalence and incidence; birth cohort- and period-specific survival; and restricted life expectancy. We illustrate this formulation using a population version of the Sick-Sicker model parameterized using publicly available demographic data from the US Census. Finally, we discuss potential extensions of the framework (e.g., migration) and provide open-source R code in a public repository.

**Highlights:**

- Population state-transition models extend cohort Markov models to open populations by tracking counts by age, calendar year, and health state, with births entering every cycle.
- Deriving transition probabilities with competing risks avoids misallocating exit probabilities at older ages, where the conditional-on-surviving approach understates disease onset by up to 17%.
- A burn-in that holds first-year rates fixed produces an initial population consistent with the model and removes start-up artifacts that can reverse projected trends.
- We define crude, age-specific and age-adjusted prevalence and incidence, survival and restricted life expectancy for population models, with open-source R code.

## 1 Introduction

Decision and policy models are widely used in health economics and medical decision making to simulate disease progression and project the long-term consequences of alternative strategies (e.g., screening interventions, treatment regimens) under uncertainty. A common modeling framework for such projections is the discrete-time cohort state-transition model (cSTM), often referred to as a Markov model. A cSTM typically follows a single closed cohort among a finite set of health states; the cohort shrinks as its members die and is not replenished. This setup is appropriate when the decision problem concerns a defined cohort, e.g., evaluating screening strategies for a cohort of 25-year-olds. However, many policy questions concern an open population whose composition changes over calendar time. For example, projecting disease prevalence in a country over the next 30 years requires accounting for aging, the entry of new birth cohorts every year, and age-specific mortality. An aging population may experience an increasing burden of chronic disease and demand for healthcare resources, even when age-specific incidence rates remain unchanged.^9^ Similar considerations apply when evaluating the benefits, harms, costs and cost-effectiveness of interventions implemented across the entire population over an extended policy horizon, such as population-wide reductions in dietary salt intake.^8^ To address this limitation, population state-transition models (pSTMs) extend the cSTM framework to an open population by tracking the number of individuals in each health state by age and calendar year. Population-level state-transition models have a long history in health policy, from the Coronary Heart Disease Policy Model^28^ to generic tools for health impact assessment,^21^ but they are rarely described in a form that modelers can reproduce. A pSTM can be viewed as a stack of synthetic cohorts (one cohort per birth year), and as a multistate Leslie matrix model^11^ with births entering exogenously, which makes it a natural bridge between decision-analytic modeling and demographic projection. Open-population models in health are often built as microsimulations,^23^ which track individual histories and are needed when transitions depend on time spent in a state or on individual attributes that cannot be easily represented by expanding the state space (e.g., complex disease and treatment histories, behavioral or socioeconomic characteristics over time, comorbidity patterns).^22^ When transitions depend only on age, calendar time, and current health state, a pSTM computes the expected number of individuals in each cell directly, without simulating individuals or controlling Monte Carlo error.^15^ Our case study, which projects the US population by single year of age over 78 years under two strategies, runs in about one second.

In this tutorial, we implement a pSTM in R with the same matrix operation used in cohort models: multiplying the distribution of individuals across health states by a transition probability matrix to obtain their distribution in the next cycle. A pSTM repeats this step for every age class in every calendar year, with a matrix specific to that age and year. Readers who know cSTMs can therefore reuse what they know, with each line of code corresponding to an equation, and the model runs fast enough for analyses that require many runs, such as probabilistic sensitivity analysis and calibration. We describe the components of a pSTM, competing risks, a burn-in, and outcomes computed from the population trace, and illustrate them with a population version of the Sick-Sicker model,^2,3,14^ parameterized with US demographic data.

## 2 Components of a pSTM

A pSTM consists of a finite, mutually exclusive, and collectively exhaustive set of health states through which individuals transition over time, just as in a cSTM.[3] Two key differences distinguish a pSTM from a cSTM. First, a pSTM tracks the number of individuals in each state rather than the proportion of a closed cohort. Counts are needed because an open population changes in size and composition as cohorts enter and individuals die, and they make the model output a population projection. Second, a pSTM is indexed simultaneously by age and calendar year, which advance together. In a discrete-time pSTM with annual cycle length, an individual aged *a* in calendar year *c*_*t*_ who survives the year is aged *a*+1 in calendar year *c*_*t*+1_. This dual indexing mirrors the structure used in Lexis-style age-period-cohort models in demography.^10,16^ Figure 1B illustrates this structure for the case study in Section 6. The youngest modeled age does not have to be zero, as population models can start at any age.

**Figure 1.**
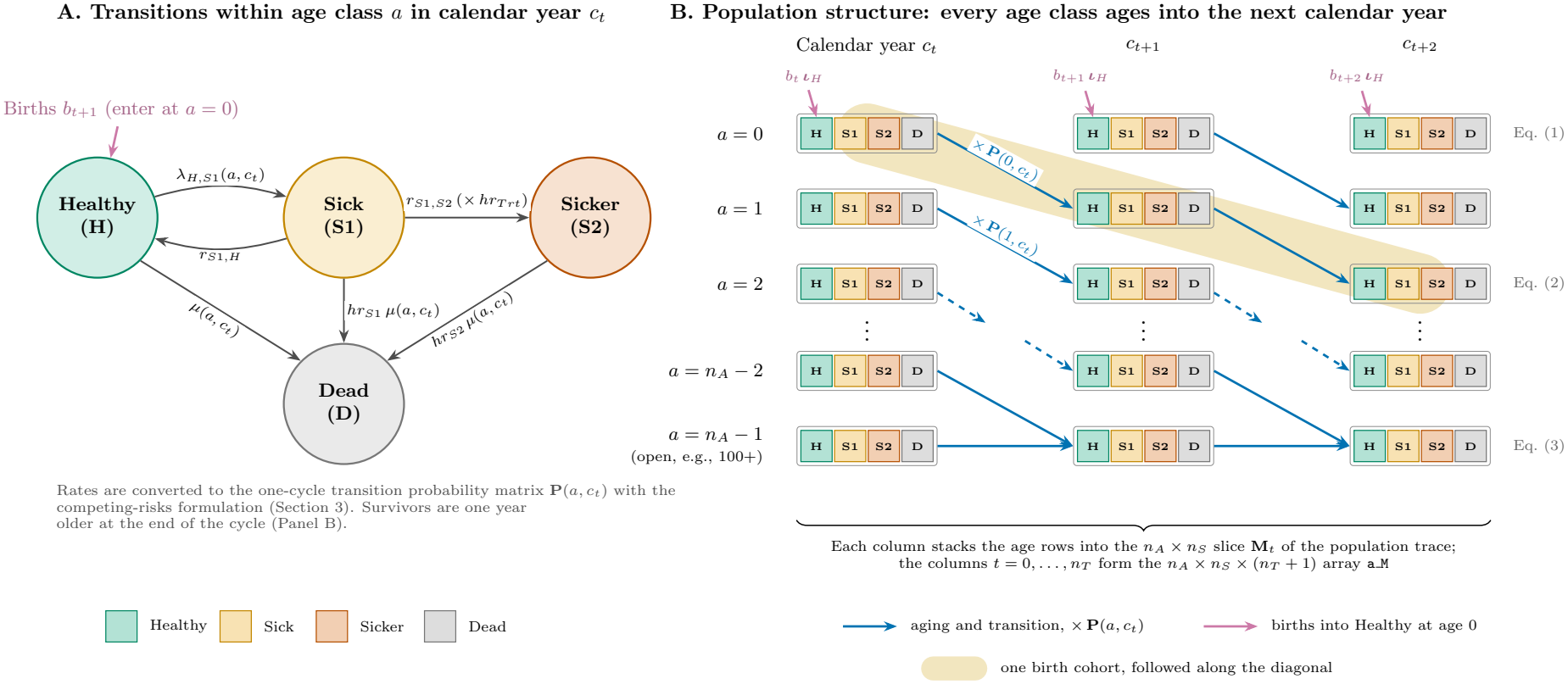
Population Sick-Sicker model. (A) Transitions within one age class *a* and calendar year *c*_*t*_; rates are converted to the transition probability matrix P(*a, c*_*t*_) with the competing risks formulation of Section 3. (B) Population structure, drawn as the population trace array M: each column is the *n*_*A*_ *× n*_*S*_ slice M_*t*_ for calendar year *c*_*t*_, with age classes as rows in the same order as in R (`a_M[,, “2023”`] for *c*_0_ = 2023), and each cell is the population state vector m(*a, c*_*t*_). An annual cycle length is used. In each cycle, every age class moves diagonally to the next age in the next calendar year while its members transition among health states (Equation 2); newborns enter the Healthy state at age 0 (Equation 1); the open oldest age class receives survivors from the age below and its own survivors (Equation 3). The shaded diagonal follows one birth cohort.

We now define the notation used throughout this tutorial. Let *n*_*S*_ denote the number of health states and *n*_*A*_ the number of age classes, with ages indexed by *a* = 0, 1, …, *n*_*A*_ − 1. The model is evaluated over *n*_*T*_ cycles, indexed by *t* = 0, 1, …, *n*_*T*_ − 1; cycle *t* runs from the beginning of calendar year *c*_*t*_ to the beginning of *c*_*t*+1_. The population is therefore recorded at *n*_*T*_ + 1 time points (calendar years 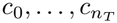), and quantities that accrue during a cycle, such as transitions, incident cases and deaths, are defined for the *n*_*T*_ cycles only. Let Δ*t* denote the cycle length, and *c*_0_ the first modeled calendar year, so that *c*_*t*_ = *c*_0_ + *t* Δ*t*. Bold symbols denote vectors, matrices, and arrays; their elements are written in plain type with subscripts.

Because most population-level inputs are reported annually, we assume an annual cycle length (Δ*t* = 1).

For a monthly cycle length, 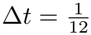.

We denote the *n*_*S*_ *× n*_*S*_ transition probability matrix for age class *a* in calendar year *c*_*t*_ as **P**(*a, c*_*t*_):

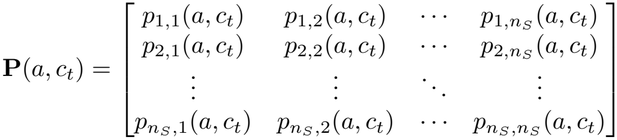

Here, *p*_*i,j*_(*a, c*_*t*_) represents the probability of transitioning from state *i* to state *j* during cycle *t* for individuals in age class *a* and calendar year *c*_*t*_. Each row *i* = 1, …, *n*_*S*_ must sum to 1, i.e., 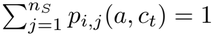. Let **m**(*a, c*_*t*_) be the 1 *× n*_*S*_ population state vector for age class *a* in calendar year *c*_*t*_:

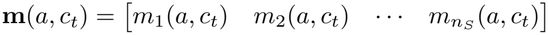

and let 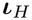 denote the 1 *× n*_*S*_ indicator row vector with a 1 for the state into which newborns enter (here, Healthy) and 0 elsewhere, so that 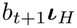 places all *b*_*t*+1_ newborns in that state as counts, not proportions. Immigration can be added the same way, as a vector of counts entering each age class (Appendix A). Each cycle does three things (Figure 1B): newborns enter the youngest age class; everyone else advances to the next age class while transitioning among health states, as a cohort does in one cSTM cycle; and the oldest, open-ended age class (e.g., 100+, the convention used in most published population counts, mortality rates, and life tables, including the Census projections used here^24,27^) retains its survivors while also receiving those who age into it. Formally, the population evolves according to

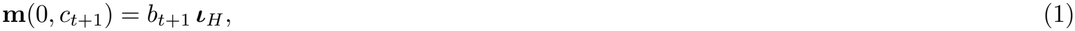

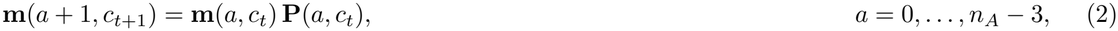

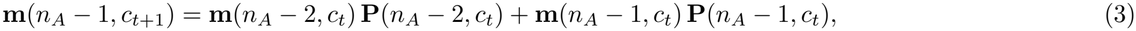

for *t* = 0, 1, …, *n*_*T*_ − 1, where *b*_*t*+1_ is the number of births entering the model at age 0 at time point *t* + 1, with the subscript indicating the entry time point.

Equation (2) is the population analog of the cSTM update, moving each age class into the next. Equation (3) defines the open oldest class, which combines those aging in from age *n*_*A*_ − 2 with its own survivors. The open class assumes that everyone aged *n*_*A*_− 1 and over shares the same transition probabilities, which is reasonable when the class is small: in the Census data, individuals aged 100+ make up 0.03% of the US population in 2023 and are projected to make up 0.29% in 2100. If instead the oldest class is closed, individuals who survive beyond age *n*_*A*_ − 1 leave the model, and the population no longer sums to the number ever alive. Because the model tracks counts, this accounting identity is checkable and we recommend verifying at every cycle that the sum of the population counts across all age classes and health states equals the initial population plus cumulative births, in the absence of migration or other external population flows.

In our case study, *b*_*t*+1_ is taken directly from census projections. However, one could also generate births from the model itself from age- and state-specific fertility rates *f*_*s*_(*a, c*_*t*_) (see Appendix A).

The population trace **M** stacks the vectors **m**(*a, c*_*t*_) into an *n*_*A*_ *× n*_*S*_ *×* (*n*_*T*_ + 1) array of counts; its first calendar-year slice is the initial population state matrix **M**_**0**_. The transition probability array **P** is four-dimensional, (*n*_*S*_, *n*_*S*_, *n*_*A*_, *n*_*T*_ + 1); its last calendar-year slice is unused by the projection; it supplies the 2100 period life table. Table 1 lists these components with their R names.

**Table 1.**
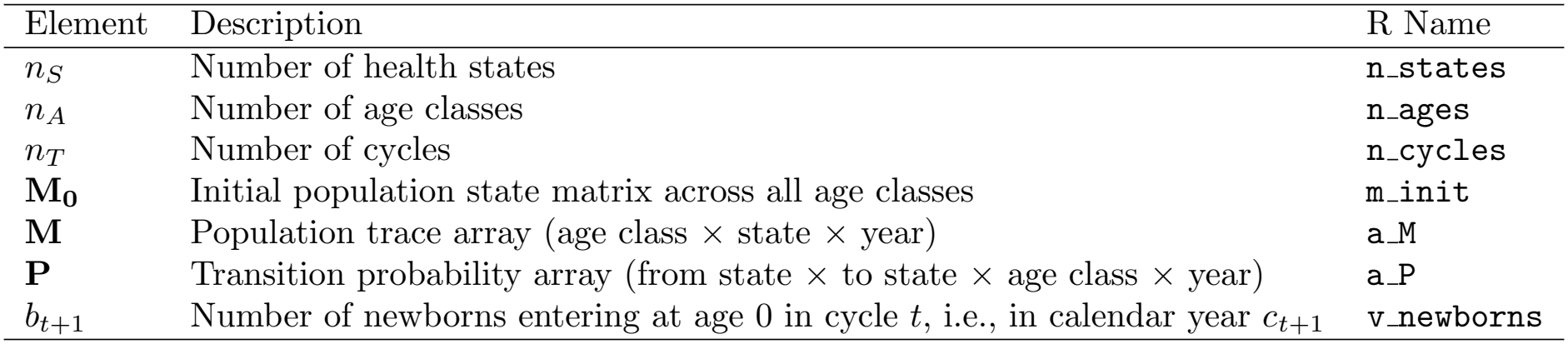
Core components of a population state-transition model and their suggested R names following the DARTH coding framework.^1^.

## 3 Competing risks formulation

Within a cycle, recovery, progression, and death are mutually exclusive competing events. Competing risks are not unique to pSTMs but are more consequential in these models: a pSTM spans the full age range, including the oldest ages, where mortality rates are substantial; as such, the way in which death and other competing transitions are modeled materially affects transition probabilities. Earlier cSTM tutorials, whose code readers are likely to reuse, instead conditioned other transitions on surviving the cycle.^2,3^ We therefore derive **P**(*a, c*_*t*_) from cause-specific rates within a competing risks framework and quantify how the two approaches differ by age.

### 3.1 Cause-specific transition probabilities

Consider the health state *i*. Let *T* _*i*_ denote the set of possible health states that can be reached from the departing state *i* other than *i* itself. We define the cause-specific rate for each possible transition for age class *a* and calendar year *c*_*t*_ as *r*_*i,j*_(*a, c*_*t*_), where *j*∈ *T* _*i*_. Then the total rate of exiting state *i* can be written as

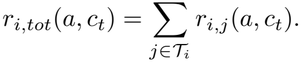

If we assume that the rate of exiting state *i* is constant during one cycle (i.e., the time until exiting state *i* is exponentially distributed), we can write the probability of exiting state *i* as

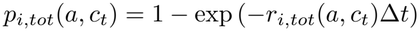

The probability of remaining in state *i* is therefore

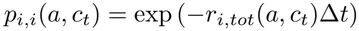

Then, the cause-specific transition probability from state *i* to state *j* is obtained by allocating *p*_*i,tot*_ in proportion to each cause:

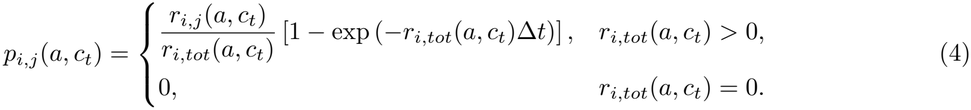

### 3.2 Comparison with the conditional-on-surviving construction

Previously published cSTM tutorials instead compute the probability of death first and apply the other transitions only to those who survive the cycle. With a single non-death transition competing with death, both constructions give the same probability of remaining in the state, but the conditional construction allocates too much of the exit probability to whichever cause is applied first (Appendix G). In our case study, it understates the probability of disease onset among Healthy individuals by 0.4% at age 60, 6.4% at age 90 and 17.3% at age 100+. We therefore use the competing risks framework throughout.

## 4 Initial conditions and burn-in

A pSTM requires an initial population state matrix **M**_0_ that specifies the number of individuals in each health state at each age in the first calendar year modeled. In practice, the population’s age distribution is usually observed (e.g., census counts by age), but its distribution across health states by age is not. Modelers often assume an age-specific health-state distribution based on external estimates or plausible models.

An initial distribution that does not align with the model’s transition rates produces a start-up artifact: during the first cycles, projected changes reflect the population moving from the assumed distribution toward the one implied by **P**(*a, c*_0_), rather than the epidemiological process of interest. Because a pSTM is typically run over decades, this transient can take up a significant part of the policy horizon and may even reverse the perceived direction of a projected trend.

We therefore recommend constructing **M**_0_ by a burn-in – a pre-simulation that generates a model-consistent health-state distribution, that is, one that the model’s own transition rates would sustain. Let **P**(*a, c*_0_) denote the transition probabilities of the first modeled year and *b*_0_ the number of births in that year. Define the auxiliary recursion

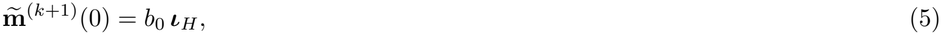

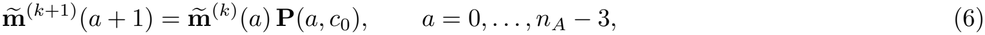

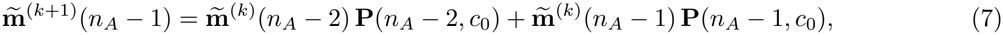

in which the transition probabilities and the number of births stay at their first-year (*c*_0_) values in every iteration, as if year *c*_0_ repeated itself. Each iteration *k* advances the population by one cycle (individuals age, transition among health states, die, and are born) but without the calendar-year changes in rates or births of the actual projection; *K* denotes the number of iterations. From any starting point, the living population converges as *K* grows to a stationary age-specific distribution across health states (we give a rule for choosing *K* below):

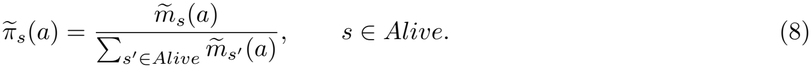

We then combine this model-consistent health-state composition with the *observed* age structure of the population in the first modeled year, *N*^*obs*^(*a, c*_0_):

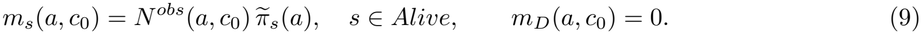

How long the burn-in must run depends on how quickly the starting population is replaced. Because births enter the youngest age class, every age class except the oldest reaches its stationary composition once it consists only of individuals born during the burn-in, which takes *n*_*A*_− 1 iterations. The open-ended oldest class takes longer, because individuals who were present at the start of the burn-in remain in it until they die. Therefore, their influence shrinks each iteration by roughly the annual probability of surviving at that age. In practice, *K* can be chosen by running the burn-in until the largest change in any 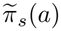 between successive iterations falls below a chosen tolerance. In our case study about two-thirds of individuals aged 100+ survive each year, so a tolerance of 10^−10^ was reached after 131 iterations; we used *K* = 200, at which the largest change was numerically zero. Because dead individuals accumulate in the open age class during the burn-in, Equation (8) normalizes over living states only. The burn-in determines only the health-state composition; population size and age structure are retained from observed data.

The resulting **M**_0_ is consistent with the model, not necessarily with history. The burn-in assumes that everyone alive at *c*_0_ experienced first-year rates throughout their life. This does not hold when rates changed before *c*_0_. In our case study, onset rates rise by 1% per year, so a 70-year-old in 2023 spent most of their life under lower onset rates than those of 2023; if that trend extended back in time, the burn-in overstates how much disease older cohorts have accumulated by *c*_0_. Appendix B describes a historical burn-in and the use of observed prevalence as alternatives. Because the recursion is linear and all births enter one state (Healthy), the proportions in Equation (8) do not depend on *b*_0_.

## 5 Computing epidemiological outcomes from a pSTM

This section defines the outcomes computed from the population trace **M** once the model has been specified (Sections 2–4); Section 6 shows how to obtain the inputs and build the model in R. We focus on epidemiological outcomes. Economic outcomes (e.g., QALYs, costs) are indexed by calendar year and computed analogously (Appendix C).^3^

### 5.1 Total population by year

Let *N*_*s*_(*a, c*_*t*_) = *m*_*s*_(*a, c*_*t*_) denote the number of individuals in state *s* for age class *a* in calendar year *c*_*t*_, and let

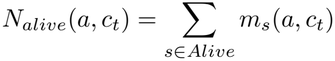

denote the number of living individuals aged *a* in that year, where *Alive* is the set of non-death health states. Summing across ages within each year gives the number of individuals in each health state and the total living population, respectively, by calendar year:

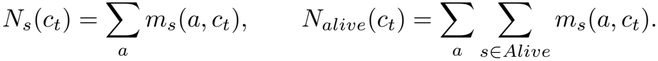

Because a pSTM tracks counts, *N*_*alive*_(*c*_*t*_) is a population projection that can be directly compared with external projections for validation. We recommend this comparison to validate the demographic component of the model before reporting any epidemiological outcomes, as a pSTM that fails to reproduce the population size and structure will misstate the burden of the disease even if age-specific rates are correct.

### 5.2 Prevalence

Prevalence is the proportion of a population in a disease state of interest. We focus on point prevalence at each time point *t* = 0, …, *n*_*T*_ (calendar year *c*_*t*_); period prevalence requires aggregating over time intervals. Prevalence can be reported at three levels of aggregation: a single number per year (crude prevalence), a function of age within each year (age-specific prevalence), or a year-specific value adjusted to a reference age distribution (age-adjusted prevalence).

#### 5.2.1 Crude prevalence

Crude prevalence in calendar year *c*_*t*_ is the proportion of the population in any disease states of interest, 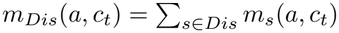 aggregated across ages:

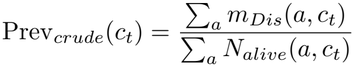

where *Dis* denotes the set of disease states. Crude prevalence summarizes the disease burden in the population as it exists in calendar year *c*_*t*_. It is influenced both by the underlying age-specific prevalence and by the age structure of the population, so two populations with identical age-specific prevalence can have different crude prevalence if their age distributions differ.

#### 5.2.2 Age-specific prevalence

Age-specific prevalence is the proportion of the living population at a given single year of age in a disease state of interest. For age *a* in calendar year *c*_*t*_:

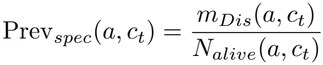

#### 5.2.3. Age-adjusted prevalence

Age-adjusted or age-standardized prevalence removes the influence of differences in age structure across populations or calendar time. Using direct standardization, age-adjusted prevalence is a weighted average of age-specific prevalence with weights obtained from a fixed reference standard population. We chose the 2000 US Standard Population as our reference population, the standard recommended by the Centers for Disease Control and Prevention (CDC) and National Center for Health Statistics (NCHS).^5,6^ Because the standard population provides weights for age groups rather than single years of age, we aggregate to the 24 groups given in the NCHS Master List (*<* 1, 1, 2–4, 5, 6–8, 9, 10–11, 12–14, 15–17, 18–19, five-year groups from 20–24 to 80–84, and 85+).^19^

We first compute the prevalence for each age group *G* in calendar year *c*_*t*_:

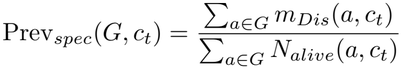

Let *w*_*G*_ be the share of the standard population in age group *G*, with ∑_*G*_ *w*_*G*_ = 1. Then:

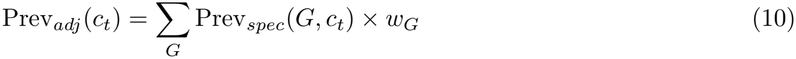

Age-adjusted prevalence is interpreted as the crude prevalence that the model would predict if the population had the age distribution of the standard population. Using the same standard across calendar years helps distinguish the contribution of changes in age-specific prevalence from the contribution of changes in age structure to the observed trend in crude prevalence. However, using aggregated age groups for standardization may not fully account for the effects of population aging, as the age distribution within each age group may change over time; this may be pronounced in the oldest age groups, especially for conditions whose prevalence increases substantially with age.

### 5.3 Incidence

Incidence is the rate at which new cases of disease arise per unit of person-time at risk.

Let *R* denote the set of states occupied by individuals at risk of entering *Dis* at the beginning of a cycle, with *R*∩*Dis* =∅ so that individuals already in a disease state are neither counted as new cases nor included in the denominator.

The number of new cases arising at age *a* during the cycle beginning in calendar year *c*_*t*_ is the number of individuals who transition from a state in *R* to a state in *Dis* (incident cases):

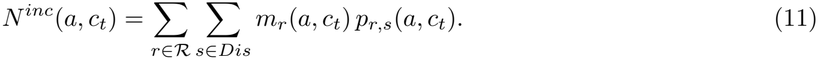

Both age and calendar year in Equation (11) are indexed at the *beginning* of the cycle; the individuals counted are aged *a* + 1 in calendar year *c*_*t*+1_, after the transition is complete.

Appendix G discusses how the choice of *R* and recovery out of *Dis* affect this definition.

As with prevalence, we report incidence at three levels of aggregation. Its denominator is person-time at risk: individuals who die or enter a disease state part-way through a cycle contribute less than a full cycle. Let 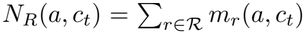 be the number at risk at the start of the cycle. Under the constant within-cycle rates used to derive Equation (4), expected person-time at risk has a closed form. For *r* ∈ *R*, let *λ*_*r*_ = *r*_*r,tot*_(*a, c*_*t*_) be the total exit rate from state *r* and 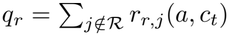 the rate of leaving the risk set. Then

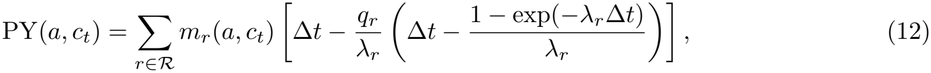

which credits individuals who leave the risk set with their expected time before exit. Crediting half a cycle instead overstates person-time, and so understates incidence, where exit rates are high; setting PY(*a, c*_*t*_) =Δ*t N*_*R*_(*a, c*_*t*_) ignores exits altogether.

#### 5.3.1 Crude incidence

The crude incidence in calendar year *c*_*t*_ is the total number of new cases arising during the cycle divided by the total person-time at risk, aggregated across ages:

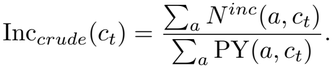

Like crude prevalence, it reflects both the underlying age-specific incidence and the age composition of the at-risk population.

#### 5.3.2 Age-specific incidence

Age-specific incidence is the rate of new cases per person-time at risk at each single year of age *a* in calendar year *c*_*t*_:

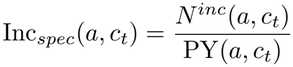

#### 5.3.3 Age-adjusted incidence

The age-adjusted incidence is the direct standardization analog of Equation 10 applied to the age-specific incidence. We first compute the incidence for each age group *G* in calendar year *c*_*t*_:

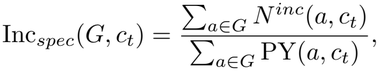

and then apply the standard population weights *w*_*G*_:

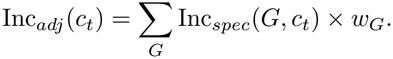

Its interpretation mirrors that of age-adjusted prevalence, with the at-risk population in place of the living population.

### 5.4 Survival

#### 5.4.1 Birth cohort-specific survival

Birth cohort-specific survival is the proportion of a birth cohort still alive after *τ* cycles. A birth cohort is identified by its calendar year of entry *c*_*b*_, and is followed longitudinally along the diagonal of the population trace through successive age-calendar year pairs (*a*_0_ + *τ, c*_*b*_ + *τ*) with *a*_0_ = 0. Thus, we define

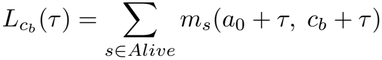

as the number of cohort members alive after *τ* cycles defined for *a*_0_ + *τ* ≤ *a*_*max*_ and *c*_*b*_ + *τ* ≤ *c*_*max*_, where *a*_*max*_ denotes the oldest modeled age class and *c*_*max*_ the final modeled calendar year. When the oldest age class is open-ended it pools individuals from different birth cohorts, so 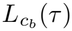 is a cohort quantity only for *a*_0_ + *τ < a*_*max*_.

The birth cohort-specific survival is then

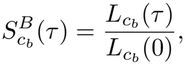

Where 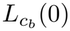 is the number of individuals entering at birth. A restriction follows from finite time horizons. A cohort can be followed for at most min(*a*_*max*_− *a*_0_ −1, *c*_*max*_ −*c*_*b*_) cycles, so cohorts entering late in the projection are observed only over a short period and their survival curves are not comparable with those of earlier cohorts.

#### 5.4.2 Period-specific survival

Period-specific survival refers to the survival obtained from a period life table constructed using age-specific transition probabilities from a fixed calendar year *c*_*t*_. It is a synthetic measure that gives the survival that a hypothetical cohort would experience if the age-specific mortality rates in a given year were applied across the cohort’s lifetime.

We construct a period life table by applying the age-specific transition matrices **P**(*a, c*_*t*_) of a single calendar year to a hypothetical cohort of size *l*_0_ that starts at age *a*_0_ (Appendix D). Writing *l*_*alive*_(*a, c*_*t*_) for the number alive at age *a* in that table, period-specific survival from age *a*_0_ to age *a*_0_ + *τ* is

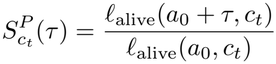

Starting the life table at age *a*_0_ with everyone in a single health state, ***π***(*a*_0_) = **ι**_*s*_ (Appendix D), gives survival conditional on being in state *s* at age *a*_0_, for example, survival after progressing to Sicker at age 65. Under the Markov assumption, this is equivalent to survival from entry into *s*; if survival depends on time spent in the state, tunnel states are needed.^2^

### 5.5 Restricted life expectancy

Life expectancy is the expected number of remaining time units an individual lives. In a discrete-time model evaluated over a finite set of ages and calendar years, it is necessarily *restricted* to a horizon *H* determined by the number of modeled age classes, the number of modeled calendar years, or both. The same quantity is known as temporary life expectancy in demography, where it is written 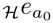,^7,24^ and as restricted mean survival time in the clinical trials literature.^25^ Write it as 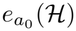 and report *H* explicitly.

Summing a survival curve over cycles credits a full cycle of survival to individuals who die within a cycle, and a full cycle to those still alive at the horizon. We therefore apply a within-cycle correction,^13^ as in the time-dependent cSTM tutorial,^2^ using the trapezoidal rule, so the restricted life expectancy from a survival curve *S*(*τ*), *τ* = 0, …, *H*, is

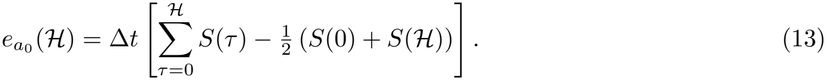

For a birth cohort entering in calendar year *c*_*b*_, the horizon for the cohort-specific life expectancy,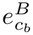 is limited by both the oldest modeled age and the last modeled calendar year; because the open oldest age class pools individuals from different birth cohorts (Section 5.4.1), a cohort is followed at most to age *a*_*max*_ − 1:

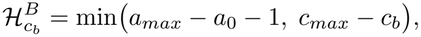

and is calculated as

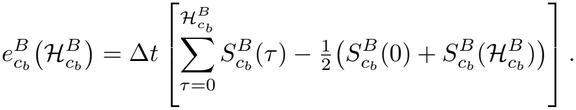

It is comparable across birth cohorts only when 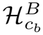 is the same for all of them.

For period-specific life expectancy, calendar time is held fixed and the horizon is determined by age alone,*H*^*P*^ = *a*_*max*_ − *a*_0_:

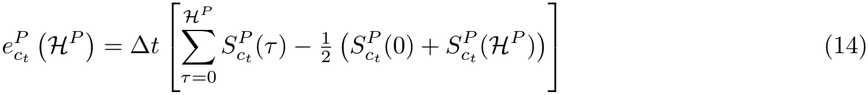

Because the oldest modeled age class is open-ended,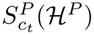 is generally greater than zero and the period life expectancy is underestimated by the person-time lived beyond age *a*_*max*_. This can be recovered by continuing the life table recursion within the open class, using **P**(*n*_*A*_ − 1,*c*_*t*_), until *l*_*alive*_ is negligible, analogous to the open interval of a standard life table.^12^

Appendix D shows how to decompose period life expectancy by health state, which gives the life years to which utility weights are applied for quality-adjusted life years.

## 6 Case study: Population Sick-Sicker model

We use the previously published Sick-Sicker model, with four states: Healthy, Sick, Sicker, Dead.^3,14^ This model can be adapted for a wide range of chronic diseases. For instance, a cancer progression model may have disease-free, localized disease, metastatic disease, and death states. For simplicity, we incorporate births into our model and do not account for migration flows (e.g., immigration, emigration). Population counts, births, and age-specific mortality rate projections (2023-2100) were obtained from the US Census Bureau.^27^ Figure 1A shows the state-transition diagram for the Sick-Sicker model as used in this tutorial.

### 6.1 Model assumptions

Table 2 lists all parameters, their R names and base-case values. All newborns start in the Healthy state (H). Healthy individuals can transition to the Sick state (S1) at an age-specific rate assumed to follow a Gompertz function with a multiplicative calendar year effect, given by `m_r_HS1`. Specifically, we modeled the baseline rate at age *a* as *λ*_0_(*a*) = *α* exp (*βa*), where *α* = 0.001 (onset rate at age 0 in 2023) and *λ*_0_(100) = 0.15, giving a value of *β* of 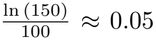. We assumed a 1% increase in the rate per year, corresponding to an age- and calendar year-specific rate *λ*_*H,S*1_(*a, c*_*t*_) = *λ*_0_(*a*) exp (*γ*(*c*_*t*_ − *c*_0_)), with *γ* = ln (1.01) and the starting year *c*_0_ = 2023. Sick individuals can progress to a more advanced stage of the disease (Sicker state; S2) at an annual rate of `r_S1S2`. Individuals in the Sicker state can only transition to the absorbing Dead state (D). Individuals in the Sick state can recover at an annual rate of `r_S1H`. Healthy individuals face the age- and year-specific Census mortality rates. Sick and Sicker individuals experience an increased hazard of death relative to Healthy individuals (hazard ratio [HR; `hr_S1 and hr_S2`] of 3.0 and 10.0, respectively). We keep this specification for comparability with earlier cSTM tutorials,^3^ although it implies more deaths than the Census mortality inputs; we quantify the discrepancy in Section 6.3.1 and give a correction in Appendix E.

**Table 2.** Model parameters, R variable names, and base-case values.

| Parameter | R Name | Base Case |
|---|---|---|
| Number of age classes (*n<sub>A</sub>*) | n_ages | 101 |
| Number of cycles (*n<sub>T</sub>*) | n_cycles | 77 (2023–2100, US Census projection horizon) |
| Number of years (*n<sub>T</sub>* + 1) | n_years | 78 |
| Health states (*n<sub>S</sub>* = 4) | v_names_states | H, S1, S2, D |
| Cycle length (Δ*t*) | delta_t | 1 |
| Number of burn-in iterations (*K*) | n_burn | 200 |
| Annual transition rates |  |  |
| Disease onset (H to S1) | m_r_HS1 | Age- and calendar year-specific |
| Onset rate at age 0 in 2023 (*α*) | r_HS1_birth | 0.001 |
| Onset rate at age 100 in 2023 (*λ*<sub>0</sub>(100)) | r_HS1_age100 | 0.15 |
| Log rate ratio for S1 per 1-year increase in age (*β*) | n_beta_age | $\frac{\ln(150)}{100}$ |
| Log rate ratio for S1 per 1-year increase in calendar year (*γ*) | n_beta_year | ln(1.01) |
| Recovery (S1 to H) | r_S1H | 0.500 |
| Disease progression (S1 to S2) | r_S1S2 | 0.105 |
| Hazard ratio of death in S1 vs. H | hr_S1 | 3.0 |
| Hazard ratio of death in S2 vs. H | hr_S2 | 10.0 |
| Hazard ratio of S1 to S2 progression under treatment | hr_S1S2_Trt | 0.6 |
| Background mortality | m_r_death_H | Age- and year-specific (US Census) |
| Births | v_newborns | US Census projections |

We use the competing risks approach (described in Section 3) to transform these rates into probabilities. We examine epidemiological outcomes under both the standard of care (SoC) and a treatment that reduces the rate of disease progression from the Sick to Sicker state by 40% (`hr_S1S2_Trt` = 0.6). Additionally, because the Census projections cover 2023–2100, the projection horizon (77 cycles) is shorter than the age range (101 age classes), so no birth cohort can be followed to extinction and all reported cohort life expectancies are restricted to the years remaining in the projection. For economic evaluations that require a lifetime horizon, the projection is extended beyond the policy horizon so that every exposed cohort is followed to the oldest age class (Appendix C).

### 6.2 pSTM implementation

The full code is available at https://github.com/janefan7/pSTM; version 0.1.1 reproduces all results reported here. We show selected chunks below.

We first created transition probability arrays for both strategies using the function below, which implements the competing risks formulation of Section 3. The SoC array uses `hr_S1S2_Trt` = 1; the treatment array uses `hr_S1S2_Trt` = 0.6, which multiplies the progression rate from Sick (S1) to Sicker (S2), `r_S1S2_Trt = r_S1S2` *×* `hr_S1S2_Trt`, and leaves all other rates unchanged.

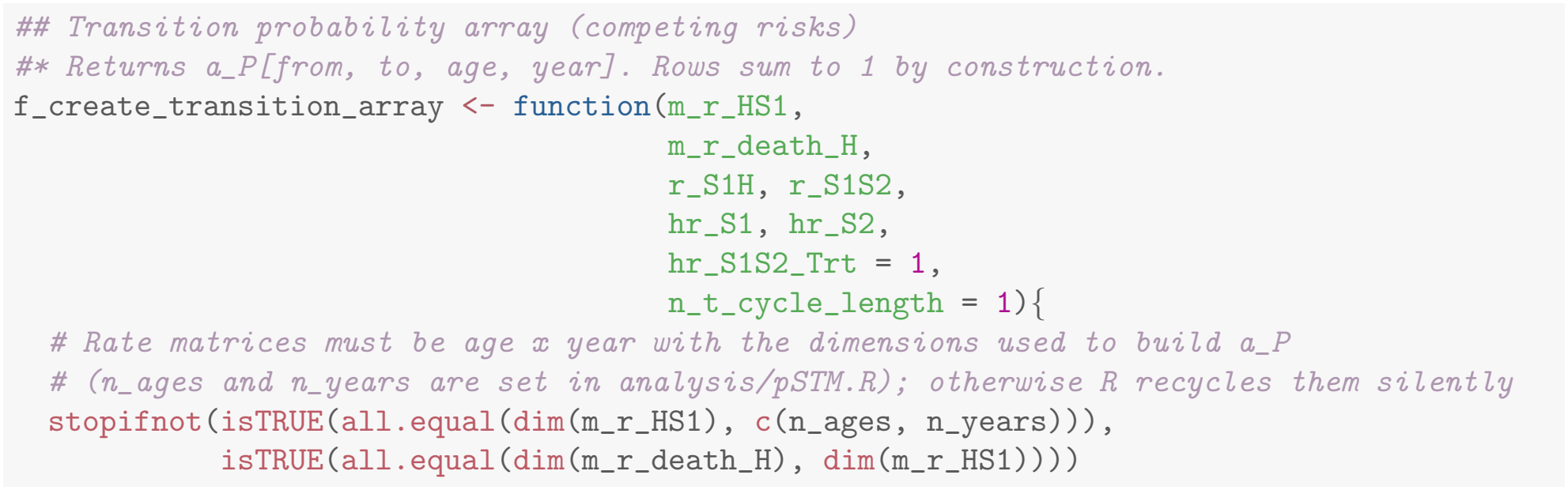
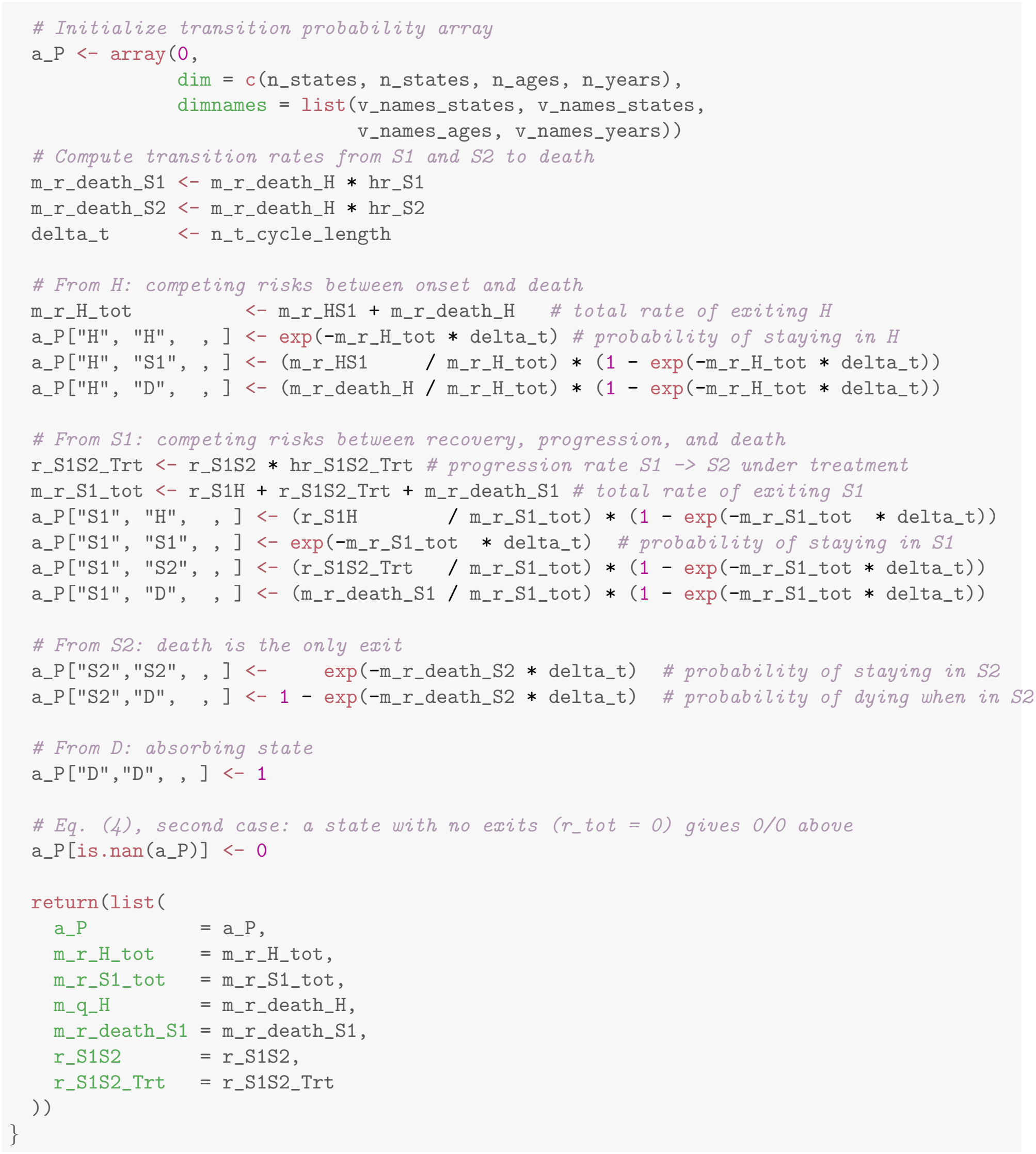

Because the 2023 health-state distribution is not observed, we applied the burn-in of Section 4 with *K* = 200 and the 2023 Census counts by single year of age to obtain `m_init`. We ran the burn-in once under the SoC and used the same initial state matrix for both strategies, so the projections differ only by the intervention.

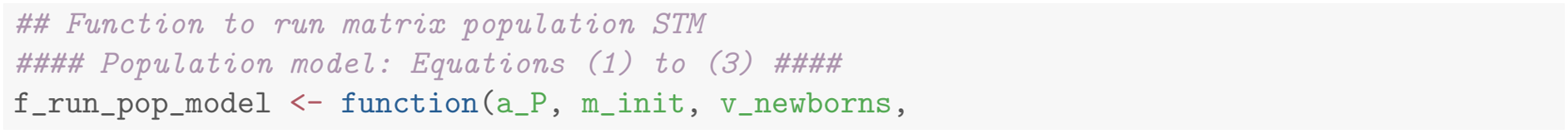
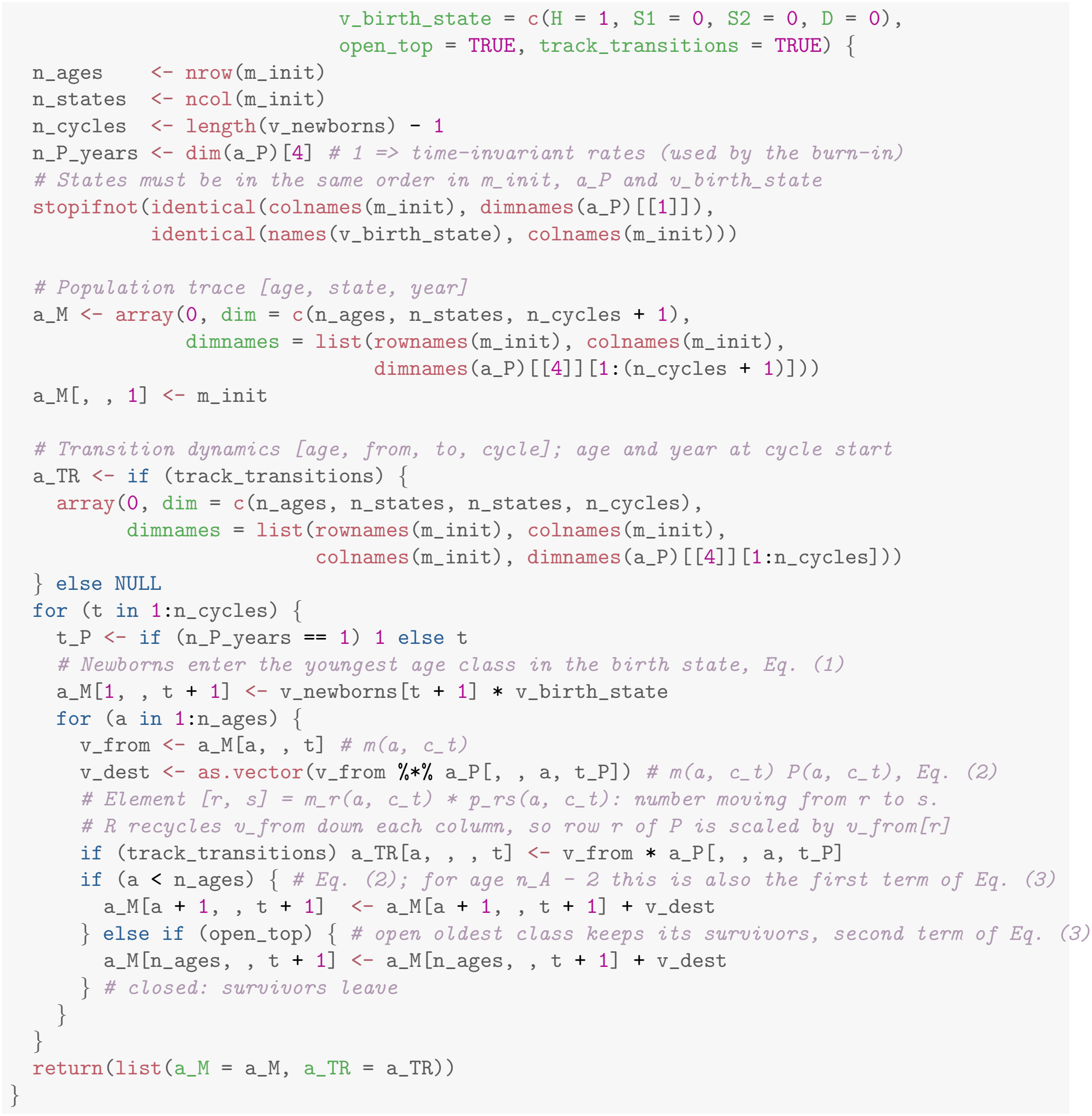

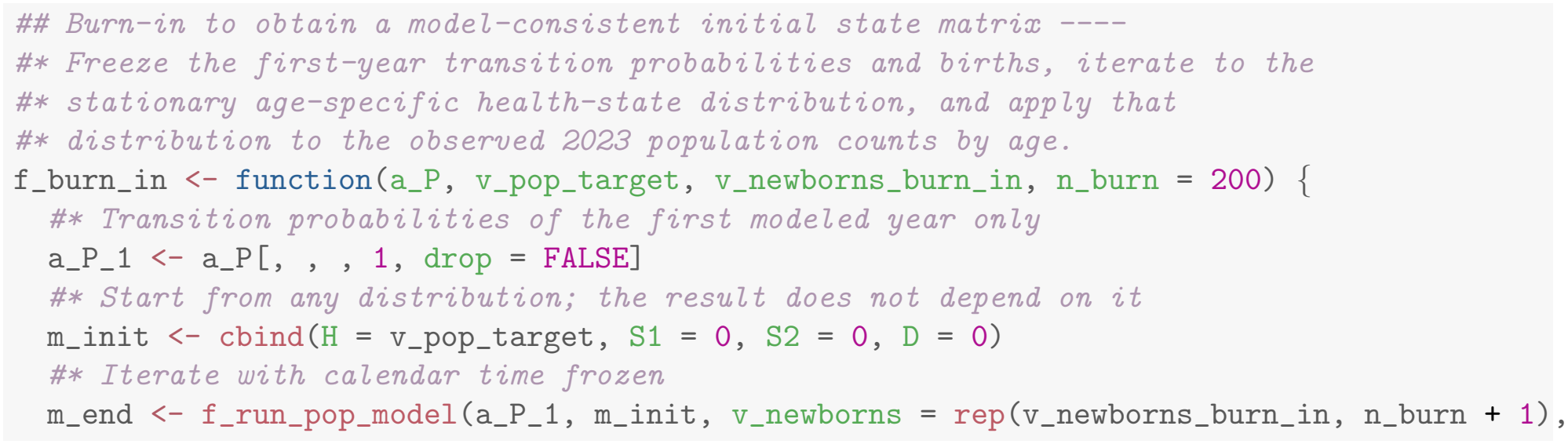
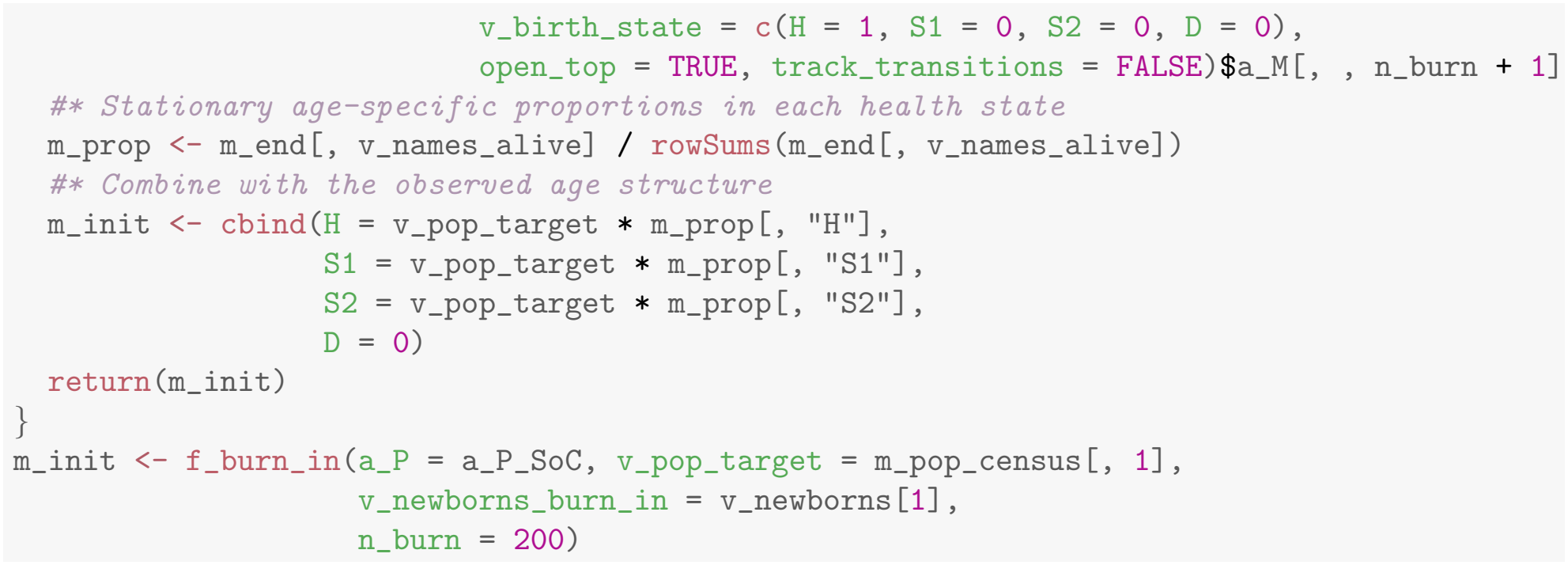

We wrapped Equations (1)–(3) in a function that returns the population trace and transition dynamics arrays,^20^ which we used to compute incidence. We then ran the model for both strategies from the same initial state matrix.

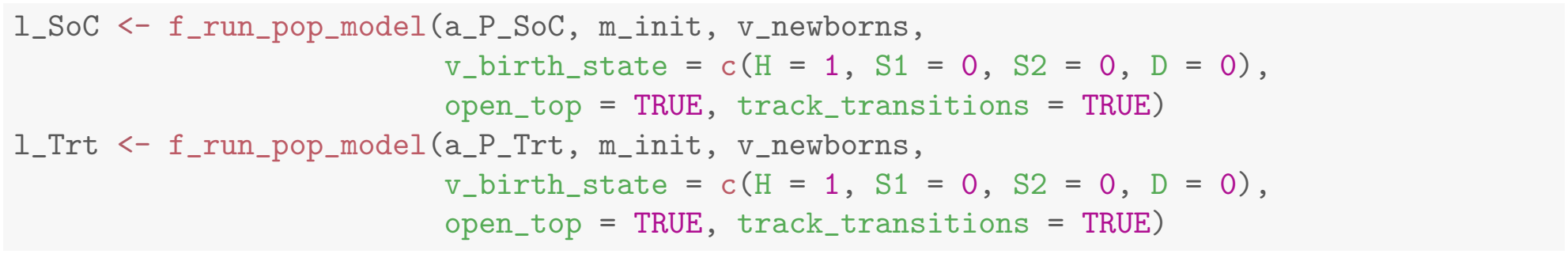

### 6.3 Results

#### 6.3.1 Demographic validation

The population counts summed across all states equaled the initial population plus cumulative births in every cycle (maximum absolute difference: 1.2 *×* 10^−7^). Under the SoC, the modeled living population was 325 million in 2050 and 284 million in 2100, compared with 361 and 366 million in the Census projection (Appendix Figure F.1). Two modeling choices explain the 82 million gap in 2100. First, the case study excludes net international migration, which the Census projection includes. Second, applying Census all-cause mortality to the Healthy state and scaling it up by hazard ratios for the Sick and Sicker states produces 26% more deaths in 2023 than the Census inputs imply, which accounts for about 22 million of the 2100 gap (Section 7). With treatment, the 2100 population was 4 million larger compared to the SoC, because fewer individuals reach the Sicker state and experience its higher mortality.

#### 6.3.2 Crude and age-adjusted prevalence and incidence

Figure 2 shows the crude and age-adjusted prevalence and incidence of the Sicker state. Under the SoC, crude prevalence rises steadily from 1.70% in 2023 to 2.33% in 2050 and 4.52% in 2100. Had we instead assumed that the proportions Sick and Sicker rise linearly with age, crude prevalence would have started at 6.36%, fallen until 2070, and come within 0.1 percentage points of the burn-in projection only in 2086. Even when rescaled to the burn-in’s 2023 prevalence, it differed from the burn-in projection by more than 0.1 percentage points from 2031 through 2059 (Appendix Figure F.2). Age-adjusted prevalence rises less, from 1.50% to 3.55%. To separate these sources of change, we used the symmetric Kitagawa decomposition to partition the change in crude prevalence between 2023 and 2100 into an age-specific prevalence component and an age-structure component,^18^

**Figure 2.**
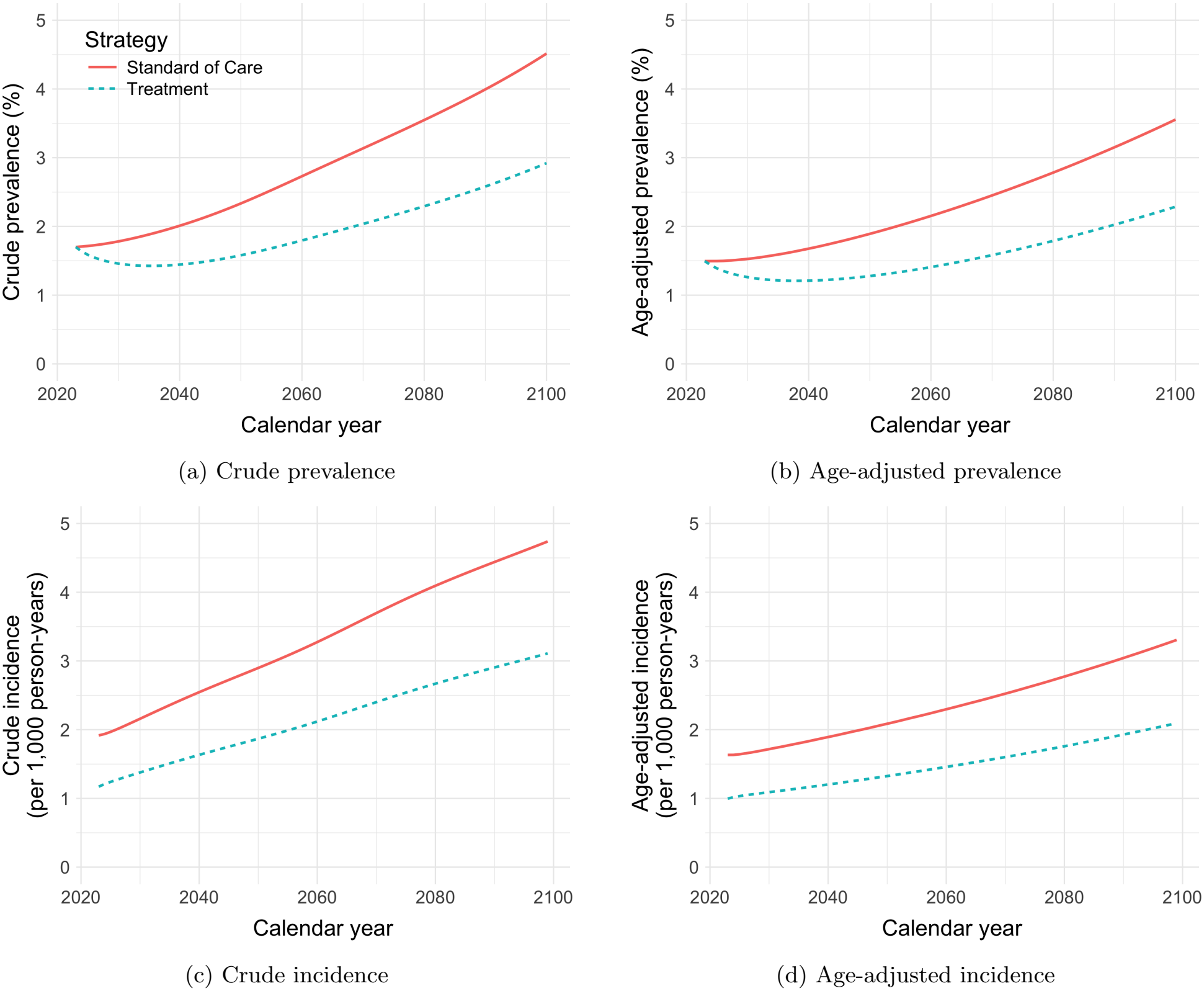
Crude and age-adjusted prevalence (%) and incidence (per 1,000 person-years) of the Sicker state by strategy, 2023–2100. Age adjustment uses the 2000 US Standard Population. Incidence is defined for cycles and is therefore reported for 2023–2099; the final modeled year has no subsequent cycle. Both strategies share the 2023 initial state matrix.

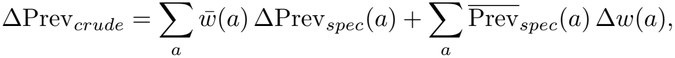

where *w*(*a*) is the share of the living population aged *a* and bars denote the average of the two years. Of the 2.82 percentage-point rise, 93% is due to rising age-specific prevalence, driven by the 1% annual increase in the onset rate, and 7% to population aging.

Conventional cohort models cannot make this decomposition because they follow a single cohort as it ages and do not track the evolving age distribution of a population over time. Under the treatment, crude prevalence falls to a minimum of 1.43% in 2035 and then rises to 2.92% in 2100. The initial decline is the response to introducing treatment into a population whose disease distribution reflects the SoC, before rising onset rates and aging take over. The relative reduction in crude prevalence is 32.3% in 2050 and 35.3% in 2100.

Crude incidence of the Sicker state, among the Sicker-free population (*R* = {*H, S*1}), rises under the SoC from 1.92 per 1,000 person-years in 2023 to 2.90 in 2050 and 4.74 in 2099. The treatment reduces it to 1.17, 1.87, and 3.11 per 1,000 person-years. Unlike prevalence, the relative reduction in incidence is greatest initially (38.9% in 2023) and declines slightly over time (34.4% in 2099). Because treatment slows progression, more individuals remain in the Sick state and are thus at risk of progressing later. Because a pSTM tracks counts, it also gives the absolute burden: under the SoC, annual incident Sicker cases rose from approximately 627,000 in 2023 to 1.3 million in 2099, and treatment averted 26 million cases over 2023–2099 (Figure 3).

**Figure 3.**
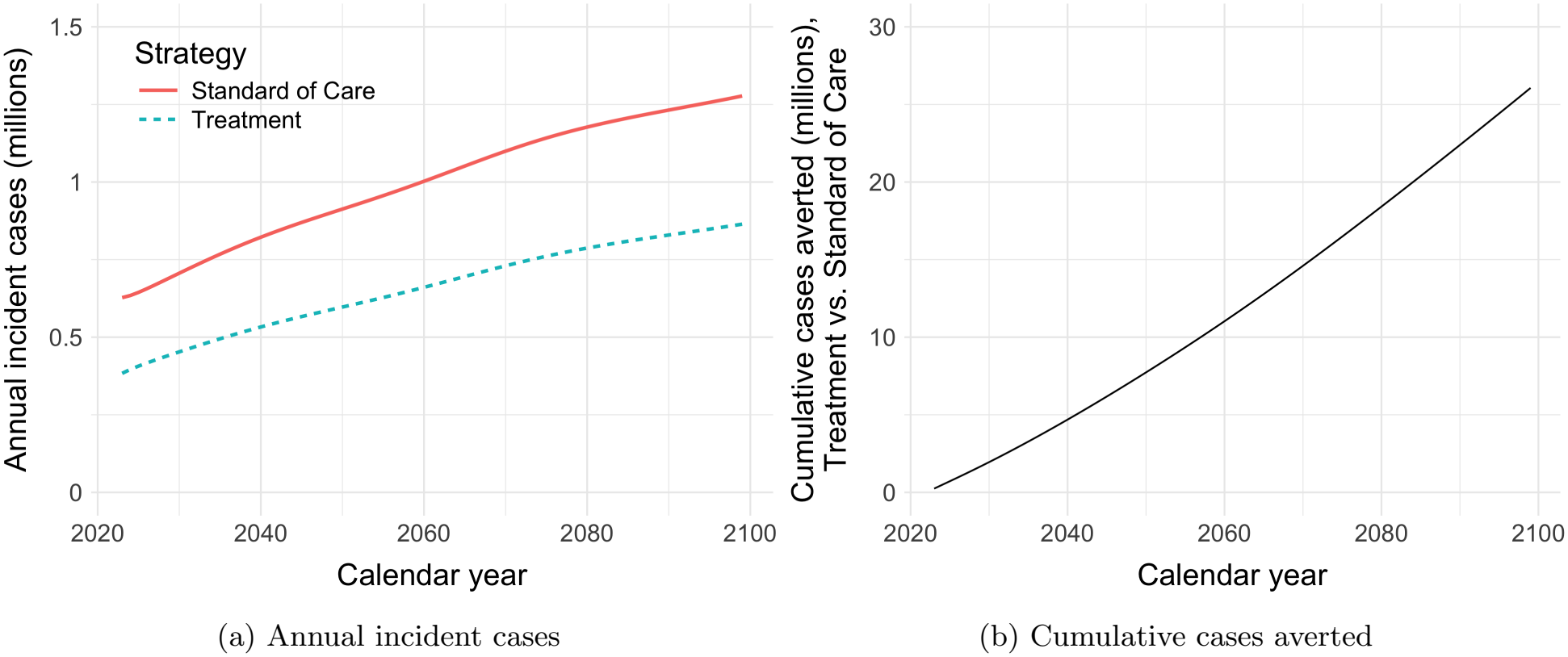
Incident cases of the Sicker state by strategy, 2023–2099. (A) Annual number of incident cases. (B) Cumulative cases averted by treatment relative to the standard of care. Both strategies share the 2023 initial state matrix.

#### 6.3.3 Age-specific prevalence and incidence

Figures 4 and 5 show age-specific prevalence and incidence of the Sicker state for selected years. As both strategies share the same 2023 initial state matrix, the treatment reduces age-specific prevalence at every age from 2 onward after the first modeled year (newborns enter Healthy, and reaching Sicker takes at least two cycles). Age-specific prevalence peaks at ages 67-72 under the SoC and 65-72 under the treatment in every year shown; the peak rises from 3.6% in 2023 to 10.8% in 2100 under the SoC and to 7.0% under the treatment. Appendix Figures F.3 and F.4 show the SoC-minus-treatment difference across all ages and calendar years.

**Figure 4.**
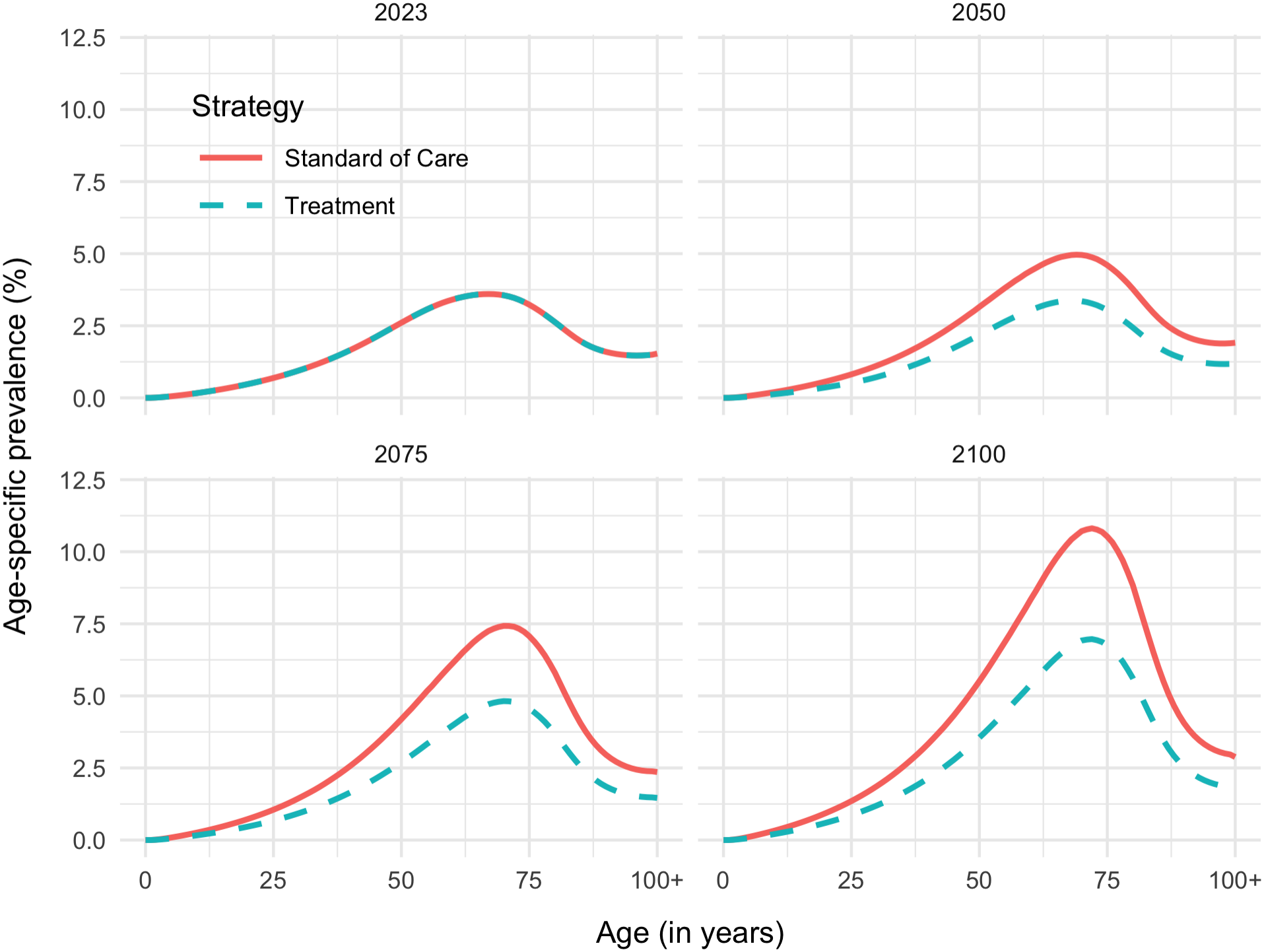
Age-specific prevalence of Sicker state by strategy for select calendar years. Both strategies share the 2023 initial state matrix. Maximum age-specific prevalence: 3.6% at age 68 in 2023 (both strategies); under the Standard of Care, 5.0% at age 69 in 2050, 7.4% at age 70 in 2075, and 10.8% at age 72 in 2100; under treatment, 3.4% at age 68 in 2050, 4.8% at age 70 in 2075, and 7.0% at age 72 in 2100.

**Figure 5.**
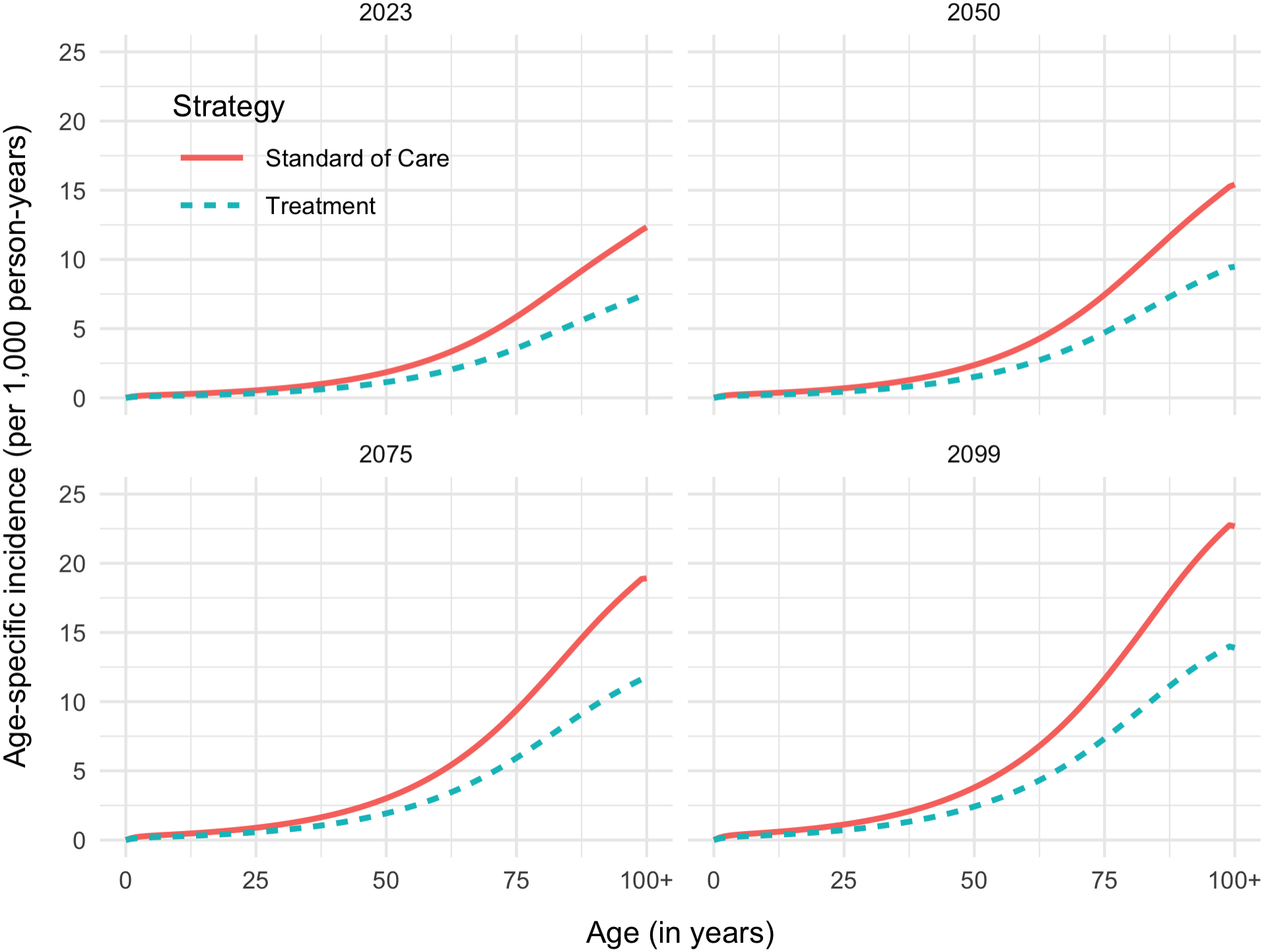
Age-specific incidence of Sicker state by strategy for select calendar years. Incidence is defined for cycles and is therefore reported for 2023–2099; the final modeled year has no subsequent cycle. Both strategies share the 2023 initial state matrix.

Age-specific incidence is lower under treatment at every age above 0 (newborns enter Healthy) and increases with age, except in the final age class. Its slight decrease from age 99 to the final class in later years reflects that this class is open-ended (100+): it pools survivors of all ages 100 and older, whose state composition and competing mortality differ from those of any single year of age.

#### 6.3.4 Survival and restricted life expectancy

Under the 2023 transition rates, period life expectancy at birth, restricted to age 100 (*H* ^*P*^ = 100), was 77.1 years under the SoC, of which 73.8 were lived in the Healthy state, 2.1 in Sick and 1.3 in Sicker (Equation 14 applied to the state-specific life-table columns). Under the 2100 rates, it was 82.3 years under the SoC and 83.5 years with treatment. For the 2023 birth cohort, the only cohort observed for the full 77-year projection, restricted life expectancy was 73.4 years under the SoC and 73.7 years with treatment 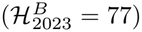. Later cohorts are observed over shorter horizons and are not compared (Section 5.5).

## 7 Discussion

Many policy questions concern populations rather than cohorts: how many people will have a disease in a given year, how an intervention’s benefits grow as the population ages, and how much of those benefits accrue to people not yet born. This tutorial extends the cohort models modelers already use into population models that can answer these questions. Our case study shows that three choices—deriving transition probabilities with competing risks, starting with a model-consistent initial population, and keeping state-specific mortality consistent with all-cause mortality—can materially change population projections, even though they are inconsequential or invisible in a cohort model.

Several considerations are specific to pSTMs. First, the transition probability array grows multiplicatively with the number of ages, years, and states. When memory is limited, age- and year-specific matrices can instead be built within the simulation loop. Second, individuals within each age, year, and state cell are interchangeable, consistent with the standard Markovian assumption. State expansion (tunnel states) to model time-in-state dependence^2^ can be combined with a pSTM by expanding the population array’s state dimension. Third, when individuals interact (e.g., infectious disease transmission), transition probabilities depend on the current population distribution, requiring a dynamic transmission model. Fourth, because the starting population’s health-state composition is rarely observed, a burn-in to make the initial state matrix consistent with the model’s transition rates should be a standard practice. When the data allow, a historical burn-in or calibration to observed prevalence is preferable (Appendix B).

Our case study excludes migration, which the Census projection includes. Immigration enters as an additive inflow and emigration as a competing absorbing state. Appendix A gives the equations and discusses immigrants’ health composition, including the healthy immigrant effect,^4,26^ and survival under migration.

A pSTM should also be checked for consistency between state-specific and all-cause mortality. Published age-specific death rates already include deaths among people with the disease. Applying these rates to the Healthy state and scaling them by hazard ratios for diseased states, as in our case study and in other cohort tutorials, therefore implies more deaths than the source data (Section 6.3.1). Appendix E shows how to solve for the Healthy-state rate so that the prevalence-weighted average hazard matches the published rate. At a minimum, we recommend comparing the model’s period life table with the one implied by the mortality inputs.

The framework extends naturally to economic evaluation and uncertainty analysis. Costs and utilities are incorporated as state rewards that vary by age and calendar year. Discounting is based on calendar time, and the policy’s analytic horizon must be distinguished from the follow-up horizon used to count outcomes among exposed cohorts (Appendix C). In probabilistic analysis, each parameter draw—including demographic inputs, where relevant—requires rerunning both the burn-in and projection, since the stationary distribution depends on the transition rates. This is inexpensive because both stages use the same model function. All code is open source and available at https://github.com/janefan7/pSTM.

## Data Availability

Data used in the case study (population counts, births, and mortality rates) are publicly available and were obtained from US Census Bureau population projections. Model inputs and the full R code (version 0.1.1) are available on GitHub at https://github.com/janefan7/pSTM

## 8 Acknowledgments

None

## Appendix A. Endogenous births and migration

### Endogenous births

Births can be generated from the model itself from age- and state-specific fertility rates *f*_*s*_(*a, c*_*t*_),

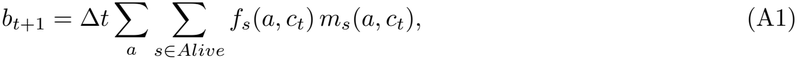

in which case the number of births responds to changes in the size and health of the reproductive-age population. This is the formulation used in demographic projection models.^11,24^

### Emigration

Add an absorbing state *E* (emigrated) to the set of health states, and let *r*_*i,E*_(*a, c*_*t*_) be the rate of emigration from each living state *i*. Emigration competes with the other transitions out of *i*: *r*_*i,E*_ is included in *r*_*i,tot*_(*a, c*_*t*_) and *p*_*i,E*_(*a, c*_*t*_) is obtained from Equation (4), with *p*_*E,E*_(*a, c*_*t*_) = 1. Emigrants are therefore retained in the population trace, as deaths are retained in the Dead state, and the set *Alive* excludes both *D* and *E*.

### Immigration

Let **g**(*a, c*_*t*+1_) denote the 1 × *n*_*S*_ vector of immigrants aged *a* in calendar year *c*_*t*+1_ entering each health state. We model immigration as an inflow occurring at the end of each cycle. The population recursion incorporating immigration would thus be

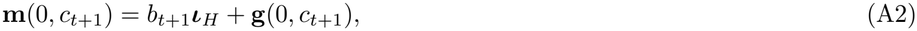

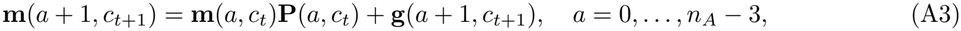

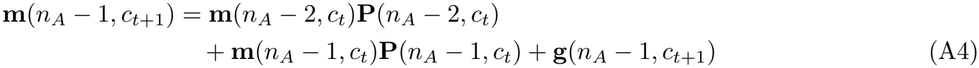

The health composition of **g** matters: foreign-born individuals are often healthier than native-born individuals of the same age, the healthy immigrant effect,^4,26^ so assigning immigrants the host population’s health-state distribution on arrival may overstate the disease burden.

### Survival with migration

With immigration, the number alive on a birth cohort’s diagonal includes individuals who entered after birth, so 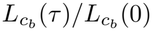 is no longer a survival probability. Survival is instead built from the cohort’s death hazards, with immigrants joining the risk set when they enter and emigrants leaving it (censoring):

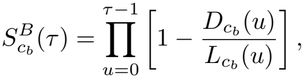

where 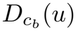 is the number of cohort members who die during cycle *u* and 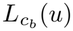 is the number alive at the start of cycle *u*, including immigrants who have entered and excluding emigrants who have left. Without migration the product reduces to 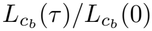. Treating emigration as censoring assumes emigrants have the same mortality as those who stay; to define survival as remaining free from death or emigration, count emigrations in 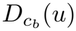 instead.

## Appendix B. Alternatives to the stationary burn-in

### Historical burn-in

When transition rates and births before *c*_0_ are available, or can be extrapolated backward from *c*_0_, the recursion in Section 4 can be run forward through past calendar years instead of holding first-year values fixed. Starting from a stationary burn-in at *c*_−*K*_ with *K* ≥ *n*_*A*_, iterate

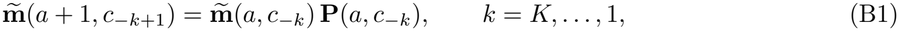

with births 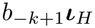 at age 0 and the open oldest class treated as in Equation (3). Each birth cohort then carries its own history into **M**_0_, and Equations (8) and (9) are applied to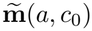.

### Observed prevalence

When age-specific prevalence by health state is measured at *c*_0_, it can be used directly to build **M**_0_. When only some states are measured, for example prevalence of the most advanced state but not of earlier ones, the measured proportions can be imposed and the burn-in used to fill in the rest, by allocating the remaining proportion at each age among the unmeasured states in the ratio given by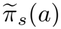. A transient after *c*_0_ then indicates that the transition rates do not reproduce the observed distribution; calibrating the rates to these targets, evaluated on post-burn-in model outputs, is preferable to masking the mismatch. In every case, comparing **M**_0_ with available cross-sectional prevalence data is a useful check of the burn-in assumptions.

## Appendix C. Discounted outcomes in a pSTM

Let **u**(*a, c*_*t*_) be the *n*_*S*_ × 1 vector of state rewards (costs or utilities) per cycle at age *a* in calendar year *c*_*t*_, and *d* the annual discount rate. Total discounted outcomes for all individuals alive during the projection are

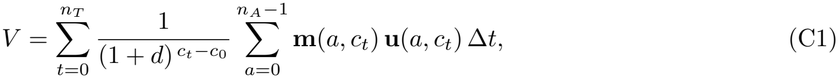

with a within-cycle correction applied to the sum over *t* as in Equation 13. If the policy applies only to individuals alive or born during an analytic horizon 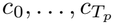, outcomes are accumulated over those birth cohorts only, followed to the end of the follow-up horizon:

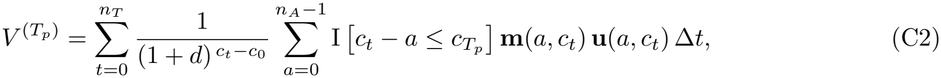

where I[·] is the indicator function, *c*_*t*_ − *a* is the birth year of age class *a* in calendar year *c*_*t*_ for all non open-ended age classes, and the projection is extended to 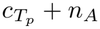 so that the youngest included cohort is followed until the maximum modeled age class. However, we note that, for an open-ended age class, which pools individuals from multiple birth cohorts, additional cohort tracking may be necessary to recover birth year. Because a pSTM has two time indices, discounting follows calendar time: regardless of age, a reward accrued in calendar year *c*_*t*_ is discounted by 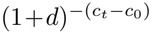, so outcomes for a birth cohort entering in a future year are discounted from that year back to *c*_0_. The policy’s analytic horizon, during which new cohorts are exposed to it, must also be distinguished from the follow-up horizon over which the outcomes of all exposed individuals are counted; Hoyle and Anderson^17^ argue that evaluations of population-wide policies should include both prevalent and incident cohorts.

## Appendix D. Period life table

Let *l*_*r*_(*a, c*_*t*_) denote the number of individuals in the period life table who are in state *r* at age *a* and *p*_*r,s*_(*a, c*_*t*_) the one-cycle transition probability from state *r* to state *s* between ages *a* and *a* + 1 under the transition rates of calendar year *c*_*t*_.

The life table is initialized with a starting value for the number alive at age *a*_0_: *l*_*alive*_(*a*_0_, *c*_*t*_) = *l*_0_, conventionally *l*_0_ = 1 or 100,000, distributed across health states according to a specified vector ***π***(*a*_0_), whose *s*-th element *π*_*s*_(*a*_0_) is the proportion of the population starting in state *s*, so that *l*_*s*_(*a*_0_, *c*_*t*_) = *l*_0_*π*_*s*_(*a*_0_) and ∑_*s*∈ *Alive*_ *π*_*s*_(*a*_0_) = 1.

Then the state-specific period life table update is

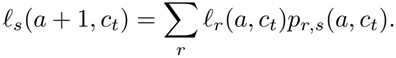

Summing over the non-death health states *s* ∈ *Alive*, the number alive at age *a* in the period life table is

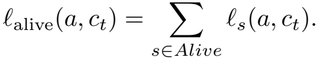

Period-specific life expectancy can be decomposed by health state by calculating period-specific survival for each health state using the state-specific life-table columns: *l*_*s*_(*a*_0_ + *τ, c*_*t*_)*/l*_*alive*_(*a*_0_, *c*_*t*_) for *s* ∈ *Alive*, rather than aggregating over all non-death states. Applying the period-specific life expectancy formula as in Equation 14, this gives the expected number of years lived in each health state. These state-specific life years are the quantity to which utility weights are applied when a pSTM is extended to quality-adjusted life years.

## Appendix E. Reconciling state-specific and all-cause mortality

Let *µ*(*a, c*_*t*_) be the published all-cause death rate and *π*_*s*_(*a, c*_*t*_) = *m*_*s*_(*a, c*_*t*_)*/N*_*alive*_(*a, c*_*t*_) the share of living individuals aged *a* in state *s*. Choosing the Healthy-state rate as

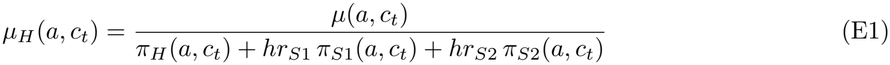

and setting *µ*_*S*1_ = *hr*_*S*1_ *µ*_*H*_ and *µ*_*S*2_ = *hr*_*S*2_ *µ*_*H*_ makes the prevalence-weighted average hazard equal *µ*(*a, c*_*t*_) at every age and year. Because *π*_*s*_ is itself a model output, *µ*_*H*_ is updated at the start of each cycle from the current state distribution and iterated during the burn-in until 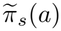 converges.

## Appendix F. Additional Figures

**Figure F.1:**
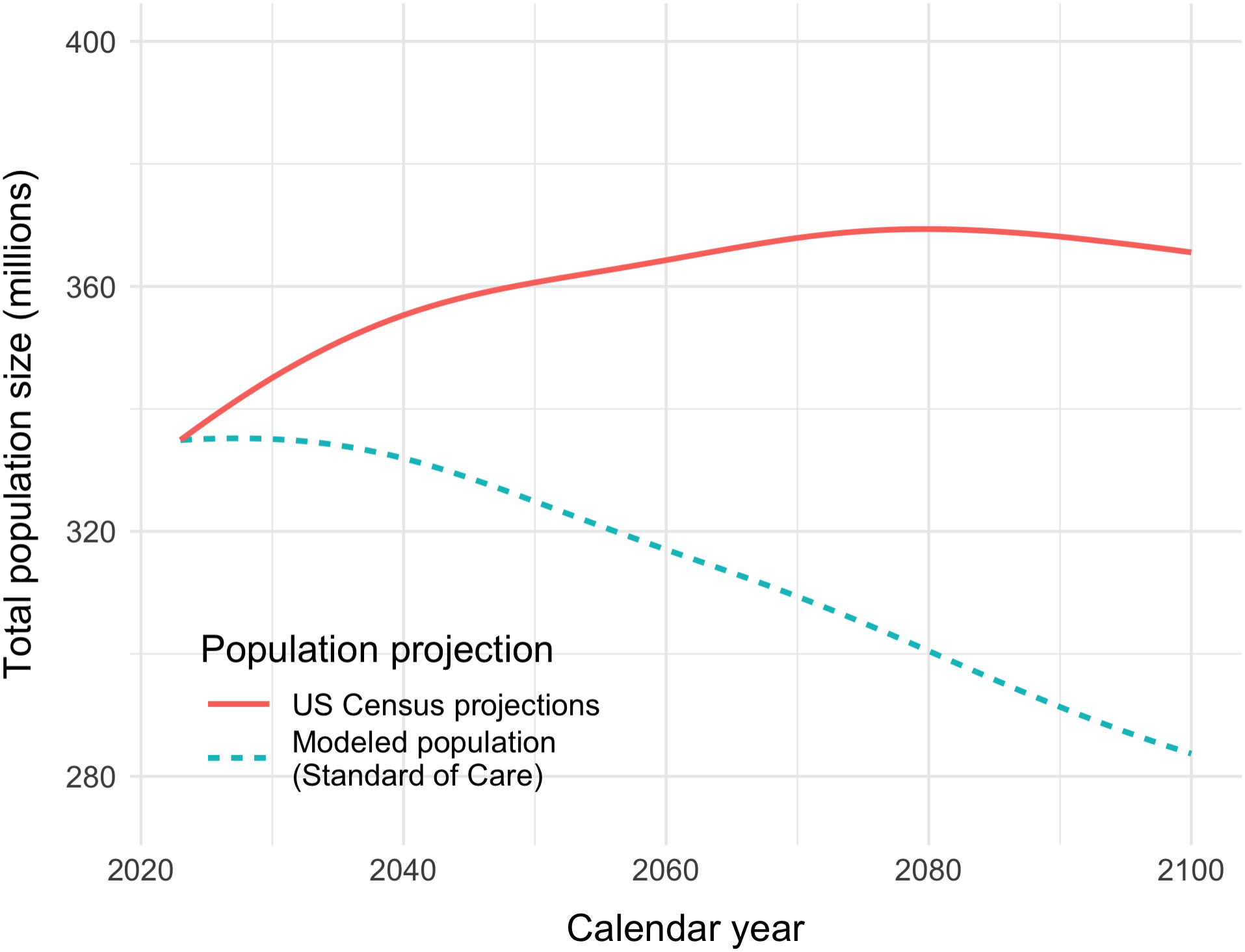
Comparison of the modeled population size (Standard of Care) with US Census projections, 2023–2100

**Figure F.2:**
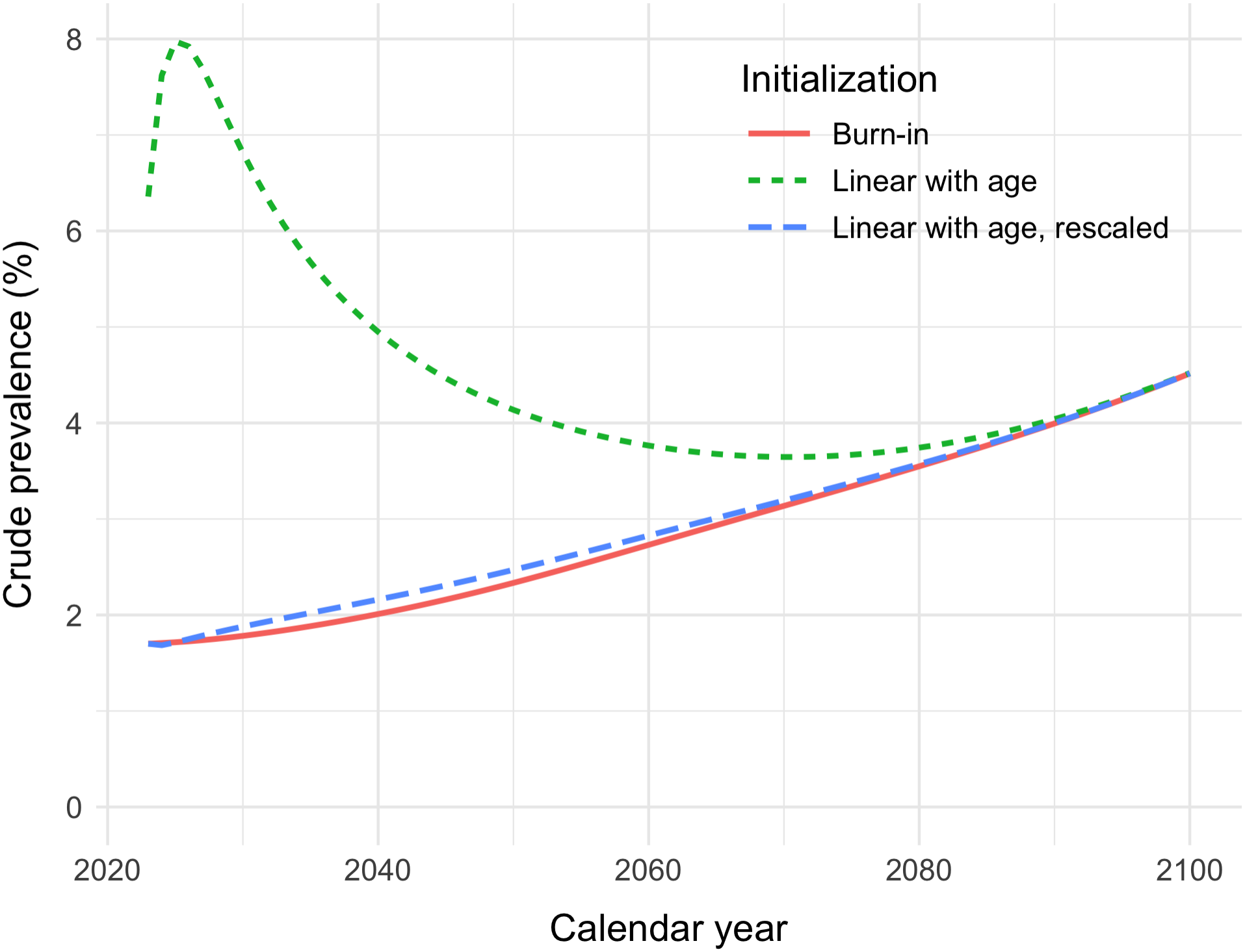
Crude prevalence (%) of the Sicker state under the Standard of Care by initialization. Burn-in: initial state matrix from the burn-in (Section 4). Linear with age: proportions Sick and Sicker rise linearly from 0 at age 0 to 64% and 16% at age 100+; crude prevalence starts at 6.36%, falls until 2070, and comes within 0.1 percentage points of the burn-in projection only in 2086. Linear with age, rescaled: the same age shape scaled to the burn-in’s 2023 shares of Sick and Sicker, so that only the age pattern differs; it deviates from the burn-in projection by up to 0.15 percentage points (in 2041) and is more than 0.1 percentage points away from 2031 through 2059.

**Figure F.3:**
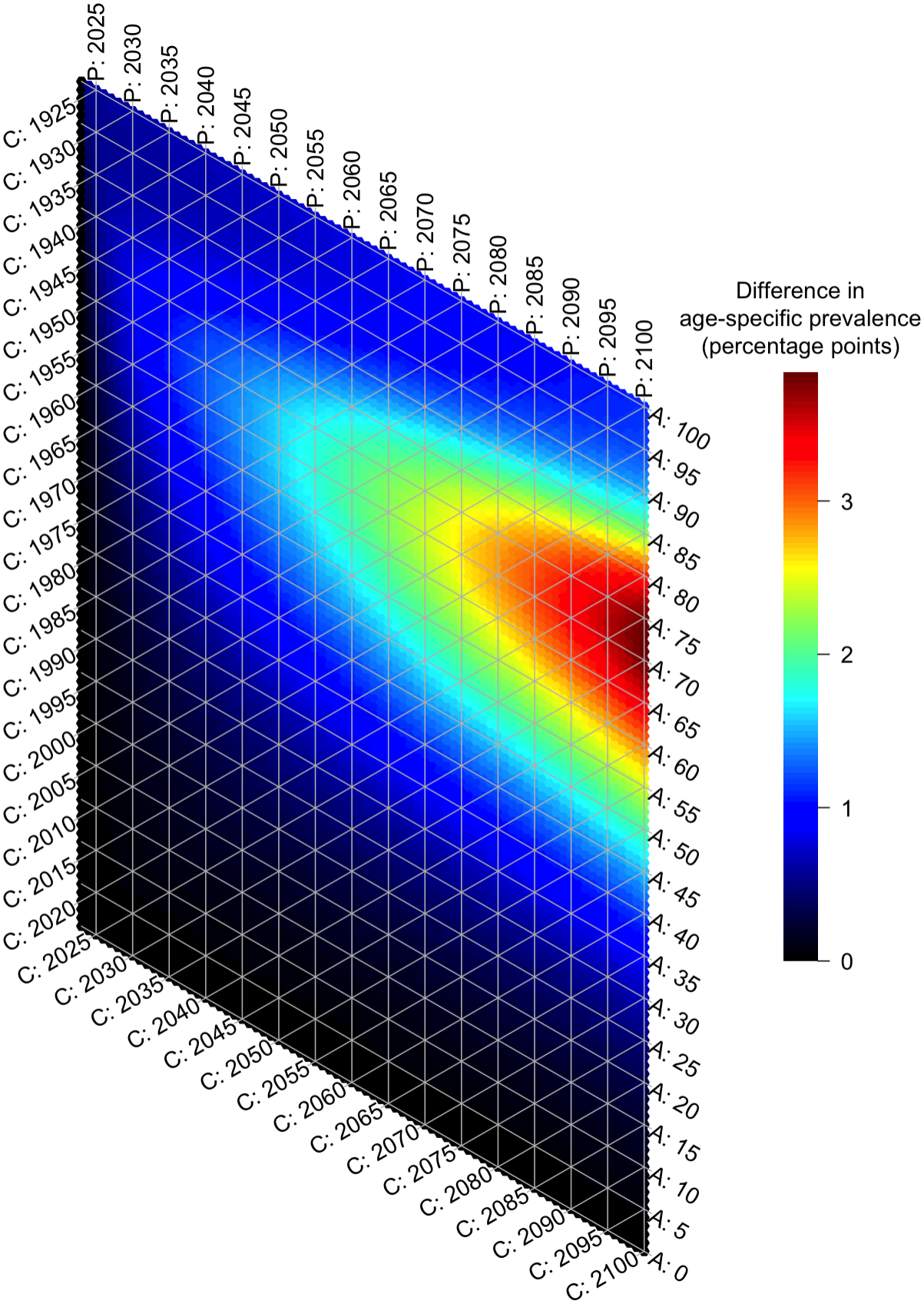
Hexamap of the difference in age-specific prevalence (percentage points) of the Sicker state, Standard of Care minus Treatment, 2023–2100. Each hexagon is a combination of age (A) and calendar year (period, P); the third axis gives the corresponding birth cohort (C = P − A). The oldest age class (labeled 100) is open-ended and includes individuals ages 100 and over. Positive values mean higher prevalence under Standard of Care. The difference grows over calendar time and is concentrated at ages 60 to 85, reaching 3.8 percentage points at age 72 in 2100.

**Figure F.4:**
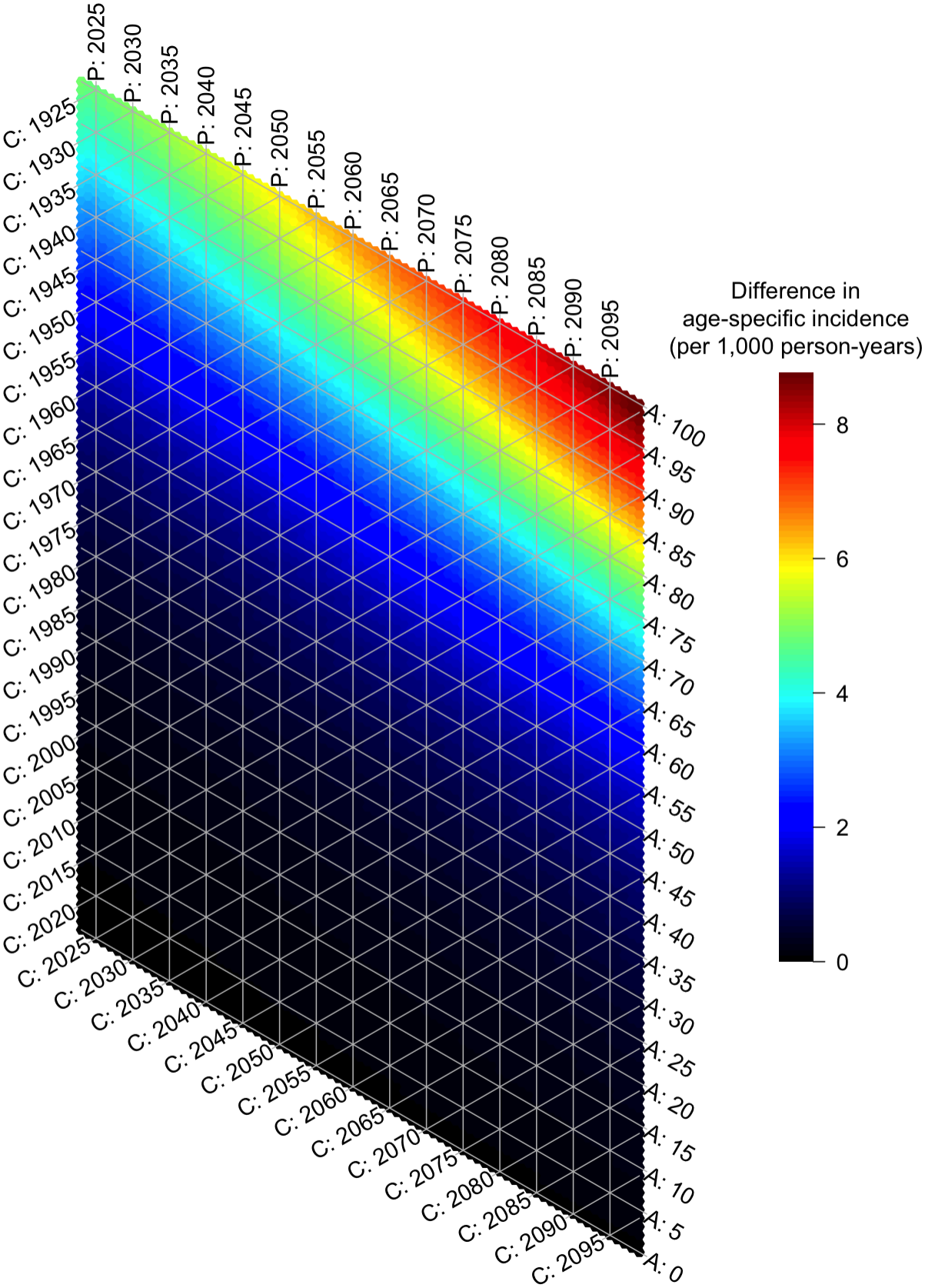
Hexamap of the difference in age-specific incidence (per 1,000 person-years) of the Sicker state, Standard of Care minus Treatment, 2023–2099. Hexagons and axes are read as in Figure F.3. Positive values mean higher incidence under Standard of Care. The difference increases with age, and after the first few cycles, with calendar time, and is largest in the open 100+ age class, reaching 8.8 per 1,000 person-years in 2099.

## Appendix G. Additional methodological details

### Conditional-on-surviving construction

Previously published cSTM tutorials construct transition probabilities by conditioning on survival: the probability of death is computed first, and transitions to non-death states are then applied to those who survive the cycle. Writing *r*_*i,D*_ for the death rate out of state *i* and *r*_*i,j*_ for a competing non-death transition, this gives 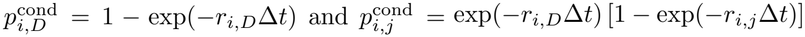.

When a single non-death transition competes with death, this construction and Equation (4) give exactly the same probability of remaining in state *i*, since 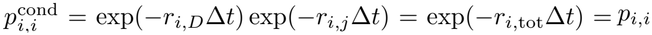. They differ only in how the total exit probability is allocated between the two causes, and the conditional construction always allocates too much of it to whichever cause is applied first. To first order, it overstates *p*_*i,D*_ by a relative factor *r*_*i,j*_Δ*t/*2 and understates *p*_*i,j*_ by *r*_*i,D*_Δ*t/*2. The discrepancy grows with the magnitude of the competing hazards.

With more than one competing non-death transition, the conditional construction is also sensitive to the order in which causes are applied, and the sign of the discrepancy is no longer determined.

### Choice of the risk set and recurrent disease

Two features of the discrete-time incidence definition in Equation (11) deserve emphasis. First, only transitions permitted by the one-cycle transition matrix contribute to Equation (11), so states in *R* from which *Dis* cannot be reached in a single cycle contribute to the denominator but never to the numerator. Restricting *R* to the states from which *Dis* is directly reachable gives a transition-specific progression rate; taking *R* as the entire disease-free population gives a broader incidence whose denominator includes individuals not at risk in that cycle and shifts with the composition of the disease-free population, even when transition probabilities are unchanged. Second, if the model permits recovery out of *Dis*, Equation (11) counts re-entries as well as first occurrences; first-ever incidence requires state expansion to distinguish never-diseased from previously diseased individuals.

